# Functional subsets of regulatory T cells predict the rate of cognitive decline in Alzheimer’s disease

**DOI:** 10.64898/2026.12.22.26371168

**Authors:** Grégoire Stym-Popper, Karen Matta, Julien Lagarde, Marine Chapey, Marie Duchamp, Francesco Carbone, Thomas Chaigneau, Virginie Puchois-Pisano, Pauline Testard, Marie-Claude Potier, Mickaël Ménager, Michel Bottlaender, Marie Sarazin, Guillaume Dorothée

## Abstract

**INTRODUCTION:** Growing evidence supports an instrumental role of adaptive immunity in the pathophysiology of Alzheimer’s disease (AD), although the impact of different T cell subsets remains poorly defined, including regulatory T cells (Tregs).

**METHODS:** We included 59 patients with clinico-biological diagnosis of AD and 33 age-matched healthy controls from the IMABio3 longitudinal study. Using flow cytometry and regression modeling, we investigate the potential impact of functional subsets of Tregs on the rate of disease progression in AD.

**RESULTS:** We evidence decreased frequencies in PD1^+^ and/or CD39^+^ naive Tregs in fast-decliner patients at the prodromal stage. Predictive modeling shows that selected Tregs immunophenotypes could predict the rate of cognitive decline in prodromal AD patients. Further combining these parameters with PET imaging of brain neuroinflammation allows distinguishing slow- and fast-decliners among all AD patients.

**DISCUSSION:** Refined peripheral immunophenotypes of functional Tregs subsets could constitute innovative prognostic peripheral immune biomarkers in AD.

## Background

Besides neuroinflammation, accumulating evidence now supports that peripheral adaptive immunity and peripheral-central immune crosstalk also play an instrumental role in the pathophysiology of Alzheimer’s disease (AD)^1^. Increased infiltration of T cells was reported in the brain of AD patients and in mouse models of AD-like pathology^2,3^, and enhanced frequencies of Amyloid-β (Aβ)-specific T cells were observed in the blood of elderly and AD patients^4^. Whereas increased proportion of activated CD8^+^ T cell subsets, including clonal enrichment of CD8^+^ TEMRA, in the cerebrospinal fluid of AD patients correlated negatively with cognition^5,6^, their antigenic specificity and role in disease progression remain ill-defined. Most studies so far focused on Aβ pathology in AD-like mice and suggest a complex role of different T cell subsets. Whereas we previously evidenced that Aβ-specific CD8^+^ T cells do not trigger detrimental autoimmune neuroinflammation^7^, other work suggested that different subtypes of Aβ-reactive CD4^+^ T cells can promote either transient meningoencephalitis and Aβ clearance^8^, increased Aβ deposition and microglial activation with worsened cognition^9,10^ or attenuated amyloidosis, decreased synaptic loss and improved memory^11,12^. Much less is known regarding the role of T cells in response to Tau pathology. Post-mortem studies suggest that T-cell extravasation in AD is driven by Tau-related neurodegeneration rather than by cerebral amyloidosis^3^. Recent data further evidence that primary Tauopathies are associated with brain recruitment of both CD4^+^ and CD8^+^ T cells^13^. Whereas recent studies in mouse models of Tau pathology support that brain-infiltrating T cells promote disease progression^14,15^, other works suggest either a beneficial or deleterious impact of selected resident CD8^+^ T cell subsets in models of either Tau or combined amyloid and Tau pathology^16,17^. Hence, different subsets of T cells may play either beneficial or detrimental roles in AD.

CD4^+^CD25^+^Foxp3^+^ regulatory T cells (Tregs) play a central role in maintaining immune tolerance and homeostasis, including suppressing inappropriate immune responses deleterious to the host^18^. We previously reported that Tregs critically control the magnitude of Aβ-specific CD4^+^ T cell responses in APPPS1 mice^19^. In addition, whereas early depletion of peripheral Tregs accelerates the onset of cognitive deficits, early chronic amplification of Tregs conversely delays the onset of cognitive symptoms in APPPS1 mice, supporting a beneficial impact of Tregs on disease progression^20^. Similar beneficial effects were reported upon early modulation of Tregs in other models of AD-like amyloid pathology^21^ or combined amyloid and Tau pathology^22^. Conversely, detrimental effects of Tregs were reported in 5xFAD mice, where later Tregs depletion associated with improved cognitive functions^23^. Altogether, these results suggest a complex role of Tregs, displaying beneficial effects in initial phases of AD-like pathophysiology and a potential subsequent detrimental impact at later stages. However, further studies remain needed in humans to better decipher the clinical relevance of Tregs including their different subsets.

Several studies reported increased frequencies of circulating Tregs in the blood of AD patients^24^, notably patients with Mild Cognitive Impairment (MCI)^25,26^, while others suggested reduced frequencies of peripheral Tregs in AD patients^27,28^. Besides frequency, previous contradictory studies suggested potential variations in Tregs functionality along disease progression. While early reports suggested an increased regulatory activity of Tregs in AD^29^, recent studies suggested decreased immunosuppressive functionality of peripheral Tregs at dementia compared to the prodromal stage^25,30^. Similarly, the frequency of PD1^−^ Tregs, supposedly more immunosuppressive, was reported to diminish in the blood of AD patients at dementia stage^24^. Hence, although Tregs homeostasis and functionality seem affected in AD, their precise alteration according to disease progression remains unclear. Such contradictory results may be related to poorly stringent clinical inclusion criteria, especially the lack of biological markers of AD, resulting in a high risk of potential misdiagnosis (particularly at prodromal stage), and the absence of strict exclusion criteria known to influence peripheral immune markers. Whereas most studies focused on variations in either Tregs frequency or functionality according to disease stages of AD, the potential impact on the rate of disease progression of altered homeostasis of functional Tregs subsets remains unknown.

## Methods

### Study design and participants

All participants were enrolled in the previously defined prospective longitudinal IMABio3 study (NCT01775696), which aimed at assessing the brain neuroinflammatory^31,32^ and systemic immune responses in AD. The study was approved by a French Ethics Committee (CPP Ile-de-France VI). Patients were included from 12/2011 to 01/2015, first at Pitié-Salpêtrière hospital until late 2013 and then at Sainte-Anne hospital, in Paris. Follow-up visits concluded in 04/2017. All subjects provided written informed consent prior to participating. Patients with AD were included according to the following criteria: (i) predominant progressive amnestic syndrome of the hippocampal type^33,34^; (ii) pathophysiological markers suggestive of AD, defined by both cerebrospinal fluid (CSF) AD profile and/or positive amyloid amyloid Pittsburgh compound B [^11^C]PiB PET imaging. Patients with AD were classified as prodromal AD (MCI-AD) when their Clinical Dementia Rating (CDR) score was 0.5, and as AD at dementia stage (D-AD) when their CDR score was ≥ 1. Controls were included according to the following criteria: (i) Mini-Mental State Examination (MMSE) score ≥ 27/30 and normal neuropsychological assessment; (ii) CDR=0; (iii) no history of neurological or psychiatric disorders; (iv) no memory complaint or cognitive deficit. We did not include subjects with (i) severe cortical or subcortical vascular lesions; (ii) history of autoimmune and inflammatory diseases or chronic migraines; (iii) history of psychiatric disorders; (iv) suspicion of alcohol or drugs abuse.

At baseline, all participants underwent the same procedure including a complete clinical and neuropsychological assessment, 3T brain MRI, [^11^C]PiB PET imaging, [^18^F]DPA-714 PET imaging for translocator protein (TSPO) and a blood sample for detailed immunophenotyping of peripheral Tregs subsets. Participants were then followed up annually with repeated standardized clinical and neuropsychological assessments, 3T brain MRI, and blood sampling for 2 years. We considered patients for whom a 2-year clinical follow-up was available, and no other potentially confounding disease had been identified at inclusion and during this period.

The affinity of the [^18^F]DPA-714 tracer for its target (TSPO) being conditioned by polymorphism within the *TSPO* gene, blood samples were drawn to characterize *TSPO* genotypes^31^. Based on the rs6971 polymorphism within the *TSPO* gene, we classified all subjects into three groups: high-affinity binders (HAB), mixed affinity binders (MAB) or low affinity binders (LAB). LAB were excluded from analyses of imaging data.

We included 59 patients with AD (n=37 MCI-AD and n=22 D-AD) and 33 age- and sex-matched healthy controls (Table 1). Among controls, 9 had positive [^11^C]PiB imaging as defined by a global cortical index >1.45 (called here PiB^+^ controls) and were analyzed separately. [^11^C]PiB PET imaging was missing for two D-AD patients, and one healthy control, who was thus considered PiB^−^ in this work.

**Table 1:**
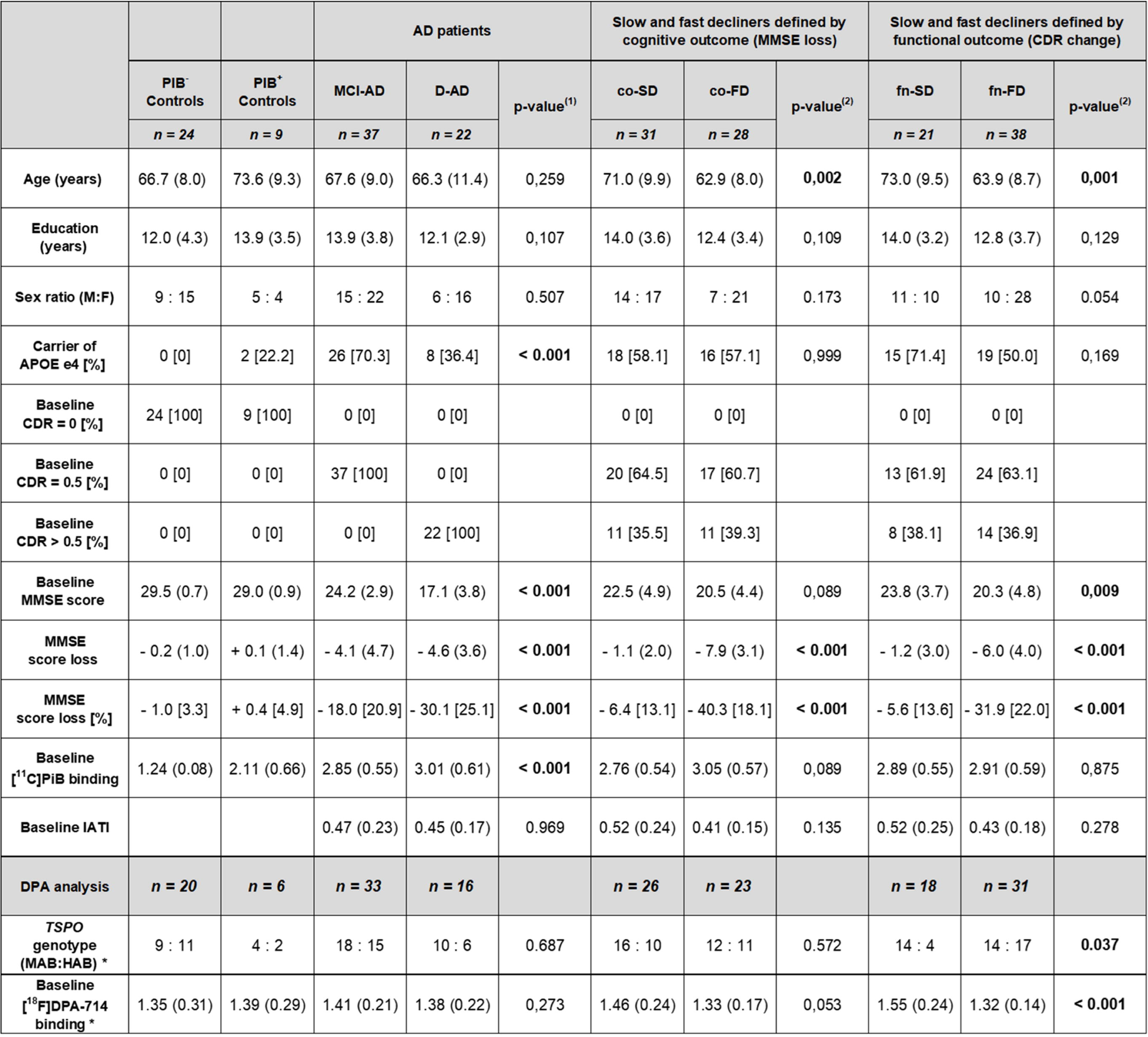
Population description. Data are represented as either mean (SD), or count [%] when relevant. * Subjects displaying a low affinity binding TSPO genotype are excluded from these measurements. Numbers in each group are displayed according to TSPO genotype (MAB : HAB). ^(1)^Kruskall-Wallis test. ^(2)^Mann-Whitney test. AD = Alzheimer’s disease; MCI-AD = AD patient with Mild Cognitive Impairment; D-AD = AD patient with Dementia; coFD = cognitive fast decliner; coSD = cognitive slow decliner; fnFD = functional fast decliner; fnSD = functional slow decliner; HAB = high affinity binder; MAB = mixed affinity binder.

|  |  |  | **AD patients** |  |  | **Slow and fast decliners defined by cognitive outcome (MMSE loss)** |  |  | **Slow and fast decliners defined by functional outcome (CDR change)** |  |  |
|  | **PIB<sup>-</sup> Controls** | **PIB<sup>+</sup> Controls** | **MCI-AD** | **D-AD** | **p-value<sup>(1)</sup>** | **co-SD** | **co-FD** | **p-value<sup>(2)</sup>** | **fn-SD** | **fn-FD** | **p-value<sup>(2)</sup>** |
|  | ***n = 24*** | ***n = 9*** | ***n = 37*** | ***n = 22*** |  | ***n = 31*** | ***n = 28*** |  | ***n = 21*** | ***n = 38*** |  |
|---|---|---|---|---|---|---|---|---|---|---|---|
| **Age (years)** | 66.7 (8.0) | 73.6 (9.3) | 67.6 (9.0) | 66.3 (11.4) | 0,259 | 71.0 (9.9) | 62.9 (8.0) | **0,002** | 73.0 (9.5) | 63.9 (8.7) | **0,001** |
| **Education (years)** | 12.0 (4.3) | 13.9 (3.5) | 13.9 (3.8) | 12.1 (2.9) | 0,107 | 14.0 (3.6) | 12.4 (3.4) | 0,109 | 14.0 (3.2) | 12.8 (3.7) | 0,129 |
| **Sex ratio (M:F)** | 9 : 15 | 5 : 4 | 15 : 22 | 6 : 16 | 0.507 | 14 : 17 | 7 : 21 | 0.173 | 11 : 10 | 10 : 28 | 0.054 |
| **Carrier of APOE e4 [%]** | 0 [0] | 2 [22.2] | 26 [70.3] | 8 [36.4] | **< 0.001** | 18 [58.1] | 16 [57.1] | 0,999 | 15 [71.4] | 19 [50.0] | 0,169 |
| **Baseline CDR = 0 [%]** | 24 [100] | 9 [100] | 0 [0] | 0 [0] |  | 0 [0] | 0 [0] |  | 0 [0] | 0 [0] |  |
| **Baseline CDR = 0.5 [%]** | 0 [0] | 0 [0] | 37 [100] | 0 [0] |  | 20 [64.5] | 17 [60.7] |  | 13 [61.9] | 24 [63.1] |  |
| **Baseline CDR > 0.5 [%]** | 0 [0] | 0 [0] | 0 [0] | 22 [100] |  | 11 [35.5] | 11 [39.3] |  | 8 [38.1] | 14 [36.9] |  |
| **Baseline MMSE score** | 29.5 (0.7) | 29.0 (0.9) | 24.2 (2.9) | 17.1 (3.8) | **< 0.001** | 22.5 (4.9) | 20.5 (4.4) | 0,089 | 23.8 (3.7) | 20.3 (4.8) | **0,009** |
| **MMSE score loss** | - 0.2 (1.0) | + 0.1 (1.4) | - 4.1 (4.7) | - 4.6 (3.6) | **< 0.001** | - 1.1 (2.0) | - 7.9 (3.1) | **< 0.001** | - 1.2 (3.0) | - 6.0 (4.0) | **< 0.001** |
| **MMSE score loss [%]** | - 1.0 [3.3] | + 0.4 [4.9] | - 18.0 [20.9] | - 30.1 [25.1] | **< 0.001** | - 6.4 [13.1] | - 40.3 [18.1] | **< 0.001** | - 5.6 [13.6] | - 31.9 [22.0] | **< 0.001** |
| **Baseline [<sup>11</sup>C]PiB binding** | 1.24 (0.08) | 2.11 (0.66) | 2.85 (0.55) | 3.01 (0.61) | **< 0.001** | 2.76 (0.54) | 3.05 (0.57) | 0,089 | 2.89 (0.55) | 2.91 (0.59) | 0,875 |
| **Baseline IATI** |  |  | 0.47 (0.23) | 0.45 (0.17) | 0.969 | 0.52 (0.24) | 0.41 (0.15) | 0.135 | 0.52 (0.25) | 0.43 (0.18) | 0.278 |
| **DPA analysis** | ***n = 20*** | ***n = 6*** | ***n = 33*** | ***n = 16*** |  | ***n = 26*** | ***n = 23*** |  | ***n = 18*** | ***n = 31*** |  |
| ***TSPO* genotype (MAB:HAB) \*** | 9 : 11 | 4 : 2 | 18 : 15 | 10 : 6 | 0.687 | 16 : 10 | 12 : 11 | 0.572 | 14 : 4 | 14 : 17 | **0.037** |
| **Baseline [<sup>18</sup>F]DPA-714 binding \*** | 1.35 (0.31) | 1.39 (0.29) | 1.41 (0.21) | 1.38 (0.22) | 0,273 | 1.46 (0.24) | 1.33 (0.17) | 0,053 | 1.55 (0.24) | 1.32 (0.14) | **< 0.001** |

Positive CSF AD profile was assessed by the Innotest Amyloid Tau Index (IATI) and was defined as positive by a score < 0.8, calculated with the formula {amyloid-β_42_/[240+(1.18 T-tau)]}. IATI score was missing for two MCI-AD and two D-AD patients in this work. According to French national regulation, healthy controls did not undergo lumbar puncture, thus resulting in no IATI data for healthy controls.

Among the 92 individuals who fulfilled all inclusion criteria, initial [^18^F]DPA-714 PET scan was carried out for 87 of them (32 healthy controls, including 8 PiB^+^ controls), 37 MCI-AD and 18 D-AD subjects. Among these 87 individuals, 75 were either TSPO mixed or high affinity binders and were included for analysis requiring [^18^F]DPA-714 PET imaging : 49 AD including 33 MCI-AD and 16 D-AD subjects; and 26 controls, including 6 PiB^+^ controls.

### Clinical, functional and cognitive assessment

Standardized neurological and neuropsychological examination was performed annually for 2 years, including the MMSE, CDR scale, Montgomery-Asberg Depression Scale (MADRS) and a standardized cognitive battery for assessing verbal and visual episodic memory, executive functions, gesture praxis, visuo-constructive functions and language. Record of medical events and current treatment were also reported.

### Definition of slow and fast decliners

After 2 years of follow-up, we used two complementary clinical outcomes to define slow (SD) and fast decliners (FD). The functional (fn) progression was assessed on the basis of the CDR change: patients with AD were classified as functional slow decliners (fnSD) when global CDR was unchanged over 2 years, and as functional fast decliners (fnFD) when global CDR increased. The cognitive (co) progression was assessed by the decline in MMSE score over time (cognitive slow decliners (coSD): MMSE score decline ≤ 4 points over 2 years; cognitive fast decliners (coFD): MMSE score decline > 4 points). The cut-off value of 4 points was determined according to knowledge based on longitudinal studies, which have shown that the minimal mean annual rate of progression of cognitive impairment was 1–2 points when assessed with the MMSE^35^.

### MRI, [^11^C]PiB-PET and [^18^F]DPA-714-PET imaging

Participants underwent MRI, [^18^F]DPA-714 and [^11^C]PiB PET imaging at inclusion. All PET examinations were performed at Service Hospitalier Frédéric Joliot (Orsay, CEA). Details on MRI and PET processing were previously described^31,32^. Briefly, PET scans were performed on a High-Resolution Research Tomograph (HRRT; CTI/Siemens Molecular Imaging). Parametric images were created using BrainVisa software (http://brainvisa.info). Standard uptake value ratio (SUVr) parametric images were constructed by dividing each voxel by the corresponding value obtained in the cerebellar grey matter, which was used as a pseudo reference region in [^11^C]PiB and [^18^F]DPA-714 PET processing.

### PBMC isolation

Whole blood samples were harvested in heparin-coated tubes to avoid fast platelet aggregation in the samples. PBMC were extracted from whole blood samples with ficoll-paque two phases density gradient centrifugation. After washings with sodium saline and counting cells, extracted PBMCs were resuspended in FBS containing 10% dimethylsulfoxide (DMSO) and frozen at −80°C at a concentration of 10 - 20 million cells per ml.

### Flow cytometry analysis

PBMCs were thawed by mixing with pre-warmed RPMI with 10% AB-group human serum. PBMCs were then washed and counted. Whole PBMCs were stained with Krome Orange-conjugated anti-CD3 (UCHT1, Beckman Coulter), anti-CD4-FITC (12B8.2, Beckman Coulter), anti-CD25-PE (4E3, Miltenyi), anti-HLA-DR-AlexaFluor700 (G46-6, BD Biosciences), anti-CD45RA-ECD (2H4, Beckman Coulter), anti-CD39-PerCP-Cy5.5 (A1, BioLegend) and biotin-conjugated anti-PD1 (eBioJ105, eBioscience) antibodies. Cells were fixed and permeabilized using the Foxp3/Transcription Factor Fixation/Permeabilization Kit (Invitrogen). Cells were then additionally stained with an AlexaFluor-647-conjugated anti-Foxp3 (259D, Beckman Coulter) antibody and APC-Cy7-conjugated streptavidin (BD Biosciences). Cells were processed with a Gallios flow cytometer (Beckman Coulter) and the data analyzed using the Kaluza software (Beckman Coulter).

### Cell sorting

For further RNA sequencing analyses, Tregs subsets were sorted from 4 healthy controls, 5 prodromal coSD, 4 prodromal coFD, 5 coSD and 5 coFD patients with dementia, selected as most representative of their clinical group. PBMCs were thawed by mixing with pre-warmed RPMI with 10% AB-group human serum, then washed and counted. Whole PBMCs were stained with anti-CD4-APC-Vio770 (REA623, Miltenyi), anti-CD25-PE (4E3, Miltenyi), anti-HLA-DR-VioBlue (REA805, Miltenyi), anti-CD45RA-PerCP-Vio700 (REA562, Miltenyi), anti-CD127-PE-Cy7 (HIL-7R-M21, BD Biosciences) and anti-PD1-PEeFluor610 (eBioJ105, eBioscience) antibodies. Cells were then additionally stained with Live/Dead Fixable Aqua Dead Cell Stain (Invitrogen) and processed with a FACSAria II flow cytometer (BD Biosciences) running on the FACSDiva software (BD Biosciences). Tregs were first defined as CD4^+^ CD25^+^ CD127^low^ and then further sorted into naive Tregs (CD45RA^+^ HLA-DR^−^), effector Tregs (CD45RA^−^ HLA-DR^−^) and terminal effector Tregs (CD45RA^−^ HLA-DR^+^). For healthy controls, an additional sample was processed and sorted into PD1^+^ naive Tregs, PD1^−^ naive Tregs, PD1^+^ effector Tregs and PD1^−^ effector Tregs. Cells were directly harvested and stored in RLT Plus buffer (Qiagen) until RNA extraction.

### RNA extraction and sequencing

RNA extraction was performed on bulk sorted cell samples as defined above, with RNeasy Plus Mini Kit (Qiagen). RNA quality and concentration were assessed with the Tapestation system (Agilent). RNA was captured with RNA Prep Ribo-Zero (Illumina), and the libraries were generated and sequenced in 100-bp paired end mode on the Illumina NovaSeq 6000 platform (Illumina) to obtain approximately 2 x 4100 million reads for the mRNA libraries and approximately 2 x 58 million fragments for the sample tag libraries. Paired-end RNAseq reads were aligned to the Ensembl [Human hg38] reference using Hisat2 and counted using featureCounts from the Subread R package. The raw count matrix was analyzed using DESeq2 (version 1.32.0). To remove the genes with very few reads, pre-filtering was applied to the raw counts’ matrix and the rows with less than 10 counts in all the samples were removed. Differential expression analysis was performed using the DESeq function with default parameters. For visualization and clustering, the data were normalized using the variant stabilizing transformation method implemented in the vst function. Pearson correlation was used as the distance measure for clustering, and the heatmaps and figures were generated using pheatmap (version 1.0.12), and ggplot2 (version 3.3.6). During exploratory analyses, it was noted that the age of the patients had a strong influence in the way the samples were clustering. To account for that, age was included in the regression formula for DESeq (∼Age + condition), and then removed following vst transformation using removeBatchEffect from the limma package (version 3.44.3). Gene set enrichment analysis was conducted using the fgsea R-package (version 1.24.0).

### Statistical analysis

Data were analyzed using GraphPad Prism 8 and the R software environment (http://www.R-project.org/). Statistical tests included Mann-Whitney non-parametric test, Kruskal-Wallis non-parametric test with post-hoc Dunn’s test and Delong test for the comparison of the area under curves (AUC) of ROC modellings. The specific tests used in each experiment are mentioned in the figure legends. Significant p-values are represented as *p < 0.05; **p < 0.01; ***p < 0.001. We used univariate and multivariate logistic regression analyses with age taken as a covariate. Validation of the logistic regression’s significance was performed with the Benjamini & Hochberg control procedure to evaluate the false discovery rate, and an additional Wald test to evaluate the statistical significance of the estimates of entry variables. We used the bootstrap approach to validate multinomial logistic regressions of interest. The bootstrap approaches were carried out for 1000 occurrences and normality of the distribution of residues was then assessed. 95% confidence intervals were then calculated according to the percentile method.

## Results

### Frequency of Tregs subpopulations does not associate with disease stage nor rate of progression

We first quantified total Tregs or subpopulations of naive, effector and terminal effector Tregs in the blood of patients with AD at either prodromal or dementia stage, compared to age- and sex-matched healthy controls. Subsets of naive, effector and terminal effector Tregs were defined according to previously described phenotypic markers^36^ (Figure 1A). We did not observe any significant difference in the peripheral frequency of either total Tregs or any of the subpopulations of naive or activated Tregs, between MCI-AD, D-AD subjects and PiB^−^ controls (Figure 1B). When we compared PiB^−^ and PiB^+^ controls, we did not find any difference in either total Tregs or subpopulations of naive or activated Tregs (Figure 1B).

**Figure 1:**
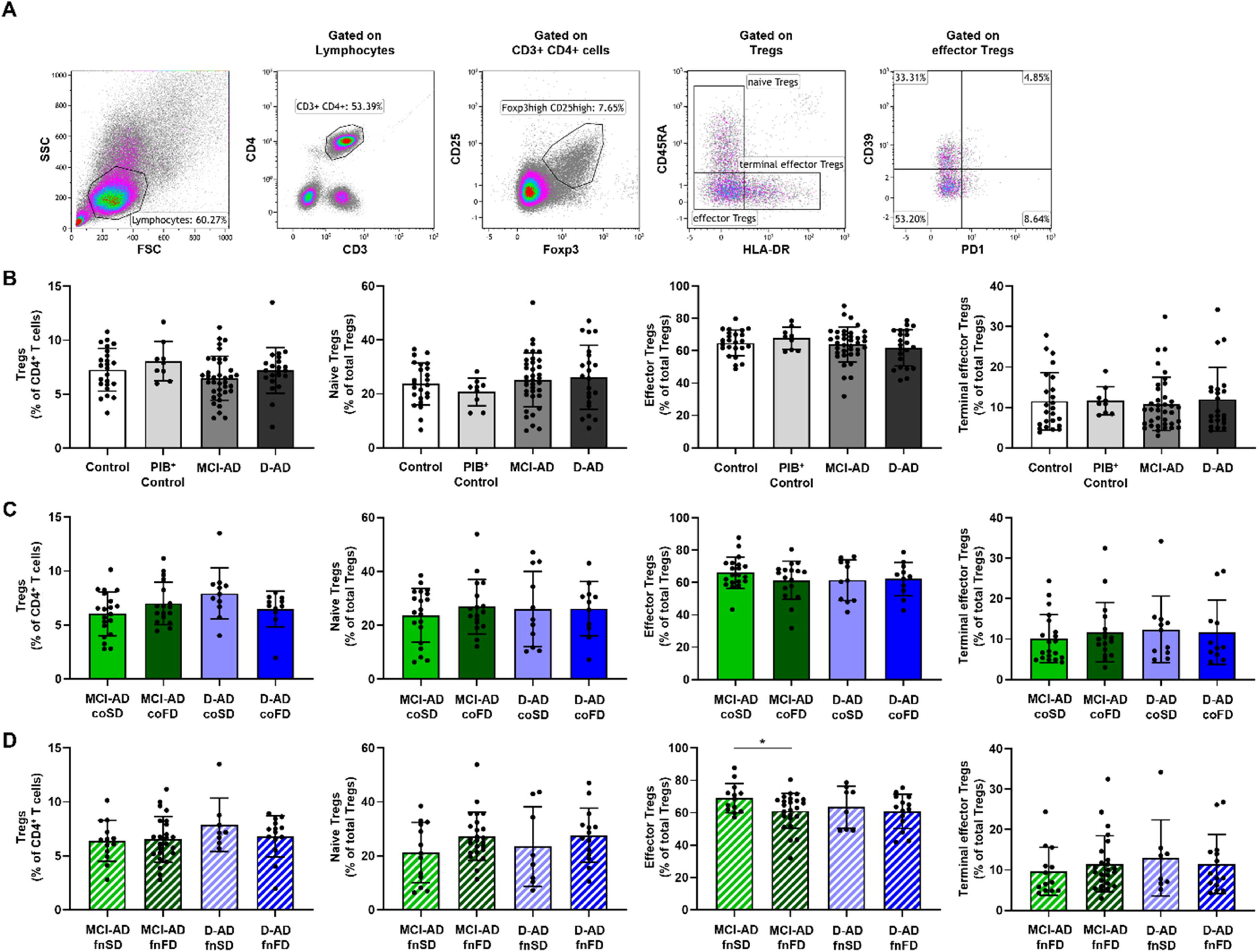
Frequency of either total, naive or activated Tregs subpopulations does not associate with disease stage nor rate of disease progression. **A.** Gating strategy for the flow cytometry analysis. Lymphocytes were first gated according to size and granularity (FSC/SSC), then Tregs identified as Foxp3^hi^ CD25^hi^ cells among CD3^+^ CD4^+^ T cells. Naive, effector and terminal effector Tregs subsets were further gated as CD45RA^+^ HLA-DR^−^, CD45RA^−^ HLA-DR^−^ and CD45RA^−^ HLA-DR^+^ respectively. **B-D**. Frequency of either total, naive, effector or terminal effector Tregs in **B)** healthy controls (n = 24), PiB^+^ healthy controls (n = 9), prodromal AD patients (MCI-AD) (n = 37) and AD patients at dementia stage (D-AD) (n = 22), **C)** cognitive slow decliner (coSD) (n = 20) or fast decliner (coFD) (n = 17) MCI-AD patients, and coSD (n = 11) or coFD (n = 11) D-AD patients, or **D)** functional slow decliner (fnSD) (n = 13) or fast decliner (fnFD) (n = 24) MCI-AD patients, and fnSD (n = 8) and fnFD (n = 14) D-AD patients. Data are presented as Mean +/− SEM. **B**. Kruskall-Wallis with post-hoc Dunn’s test. **C, D**. Mann-Whitney test. *p < 0.05; **p < 0.01; ***p < 0.001.

We then compared the frequencies of either total Tregs or Tregs subpopulations in slow and fast AD decliners. We did not observe any difference in the peripheral frequency of either total Tregs or subpopulations of naive, effector or terminal effector Tregs between slow and fast decliners, whether defined on the cognitive (Figure 1C) or functional scale (Figure 1D). A slight significant but only marginal decrease in the frequency of peripheral effector Tregs was observed in prodromal fnFD patients (Figure 1D).

### Altered homeostasis of PD1^+^ and/or CD39^+^ subsets of naive Tregs according to disease progression

To further refine the analysis of functional Tregs subsets, we evaluated the mean fluorescence intensity of CD25, as well as the percentage of Tregs expressing PD1 and/or CD39 (Figure 1A), within naive, effector and terminal effector Tregs subpopulations.

No statistical differences were found when assessing the level of CD25 expression in the different Tregs subsets, neither between AD patients and PiB^−^ controls, nor between PiB^−^ and PiB^+^ controls, nor between patients at different disease stages (MCI-AD or D-AD groups), nor even according to the rate of disease progression (Supplementary Figure 1).

The frequency of PD1^+^ and/or CD39^+^ Tregs subsets was not significantly different in patients at different disease stages (MCI-AD and D-AD groups compared directly or to PiB^−^ controls) or between PiB^−^ or PiB^+^ controls (Figure 2A, Supplementary Figure 2A, Supplementary Figure 3A). We then assessed the frequency of PD1^+^ and/or CD39^+^ Tregs functional subsets according to the rapidity of disease progression. Whereas no difference was observed in PD1^+^ and/or CD39^+^ Tregs within effector (Supplementary Figure 2B-C) or terminal effector Tregs (Supplementary Figure 3B-C), we observed a significant decrease in both PD1^+^ or CD39^+^ naive Tregs in cognitive fast decliners compared to slow decliners, at the prodromal stage (Figure 2B). This was further strengthened by a sharply decreased frequency of double positive CD39^+^PD1^+^ naive Tregs in both cognitive and functional fast decliner prodromal patients compared to slow decliners (Figure 2B-C). In D-AD patients, we observed an opposite increase in PD1^+^ naive Tregs in cognitive fast decliners compared to slow decliners.

**Figure 2:**
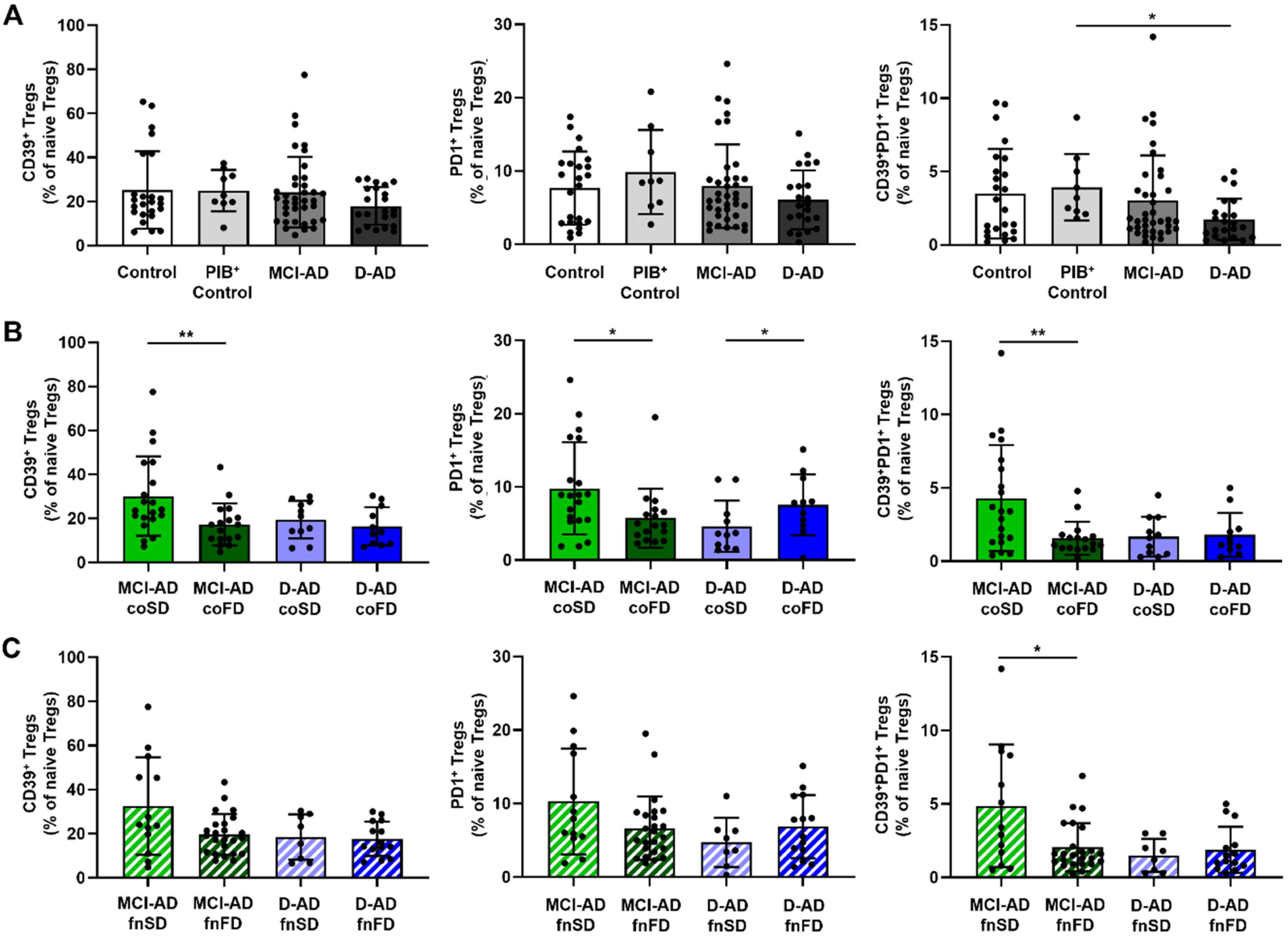
Altered homeostasis of CD39^+^ and/or PD1^+^ functional subsets of naive Tregs according to the rate of disease progression. Frequency of CD39^+^, PD1 ^+^ or CD39^+^PD1^+^ naive Tregs in **A)** healthy controls (n = 24), PiB^+^ healthy controls (n = 9), prodromal AD patients (MCI-AD) (n = 37) and AD patients at dementia stage (D-AD) (n = 22), **B)** cognitive slow decliner (coSD) (n = 20) or fast decliner (coFD) (n = 17) MCI-AD patients, and coSD (n = 11) or coFD (n = 11) D-AD patients, or **C)** functional slow decliner (fnSD) (n = 13) or fast decliner (fnFD) (n = 24) MCI-AD patients, and fnSD (n = 8) and fnFD (n = 14) D-AD patients. Data are presented as Mean +/− SEM. **A**. Kruskall-Wallis with post-hoc Dunn’s test. **B, C.** Mann-Whitney test. *p < 0.05; **p < 0.01; ***p < 0.001.

Overall, these results suggest that the frequency of broad Tregs subsets does not significantly vary according to disease stages in AD. However, homeostasis of selected functional subsets of Tregs is altered according to the rate of disease progression, with reduced PD1^+^ and/or CD39^+^ naive Tregs in prodromal cognitive fast decliners, and increased PD1^+^ naive Tregs in cognitive fast decliners at dementia stage. These data suggest an altered homeostasis and functionality of naive Tregs in fast decliner AD patients, which appears to be disease stage dependent.

### Transcriptomic signature of PD1^+^ naive Tregs evidences a specific functional profile

Naive PD1^+^ Tregs show a particular variation pattern, which seems to vary according to the rate of cognitive decline in a disease stage-dependent manner. To further define the functional profile of PD1^+^ naive Tregs, we sorted PD1^+^ and PD1^−^ subsets of either naive or effector Tregs from healthy donors of our cohort (n=5) and characterized their transcriptomic signatures. Using bulk RNAseq analysis, the 120 top differentially expressed genes evidence a clear striking different core transcriptomic profile of PD1^+^ naive Tregs, suggesting distinct functional capabilities of this Tregs subset as compared to either PD1^−^ naive Tregs, and PD1^+^ or PD1^−^ effector Tregs, which all display more similar transcriptomic signatures that segregate less efficiently (Figure 3A). Gene set enrichment analysis of differentially expressed genes in PD1^+^ and PD1^−^ naive Tregs revealed an increase in oxidative phosphorylation and mitochondrial electron transport chain function in PD1^+^ naive Tregs (Figure 3B). Conducting similar analyses in effector Tregs confirmed that cell surface expression of PD1 is associated with increased mitochondrial activity (Figure 3C).

**Figure 3:**
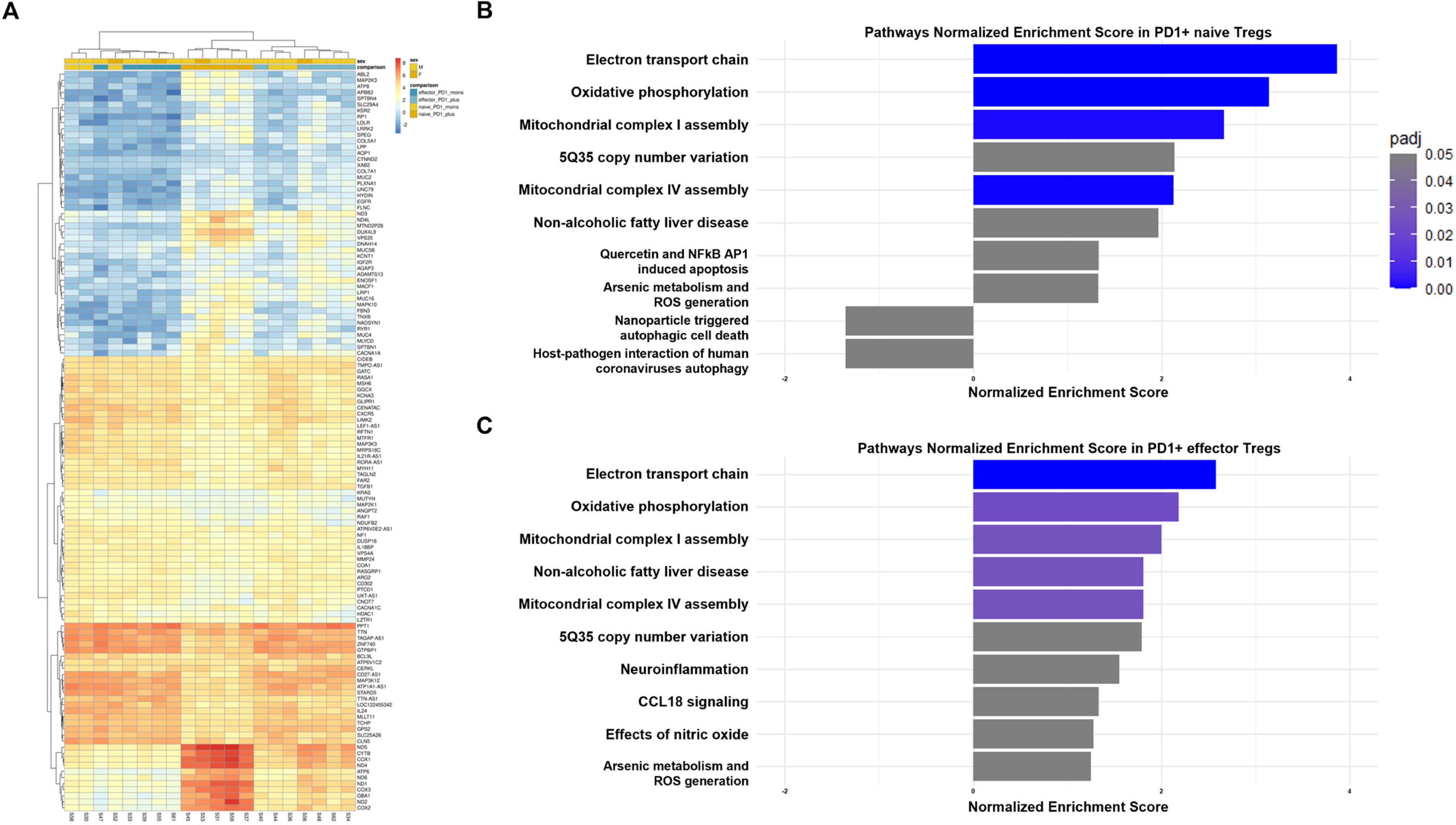
Transcriptomic signature of PD1^+^ naive Tregs evidences a specific functional profile. **A.** Heatmap of 120 top differentially expressed genes in PD1^+^ and PD1^−^ subsets of either naive or effector Tregs from healthy controls (n=5). Tregs subsets were FACS-sorted according to activation markers and their expression of PD1, then directly processed for bulk RNAseq analysis. **B, C.** Normalized top 10 enriched pathways in **B)** PD1^+^ naive Tregs or **C)** PD1^+^ effector Tregs from healthy controls (n=5) compared to their PD1^−^ counterparts. Wald test-adjusted log 2-fold changes of differentially expressed genes were processed for gene set enrichment analysis with the fgsea R-package.

As PD1^+^ naive Tregs were the most prominently altered according to the rate of disease progression (Figure 2D), we investigated whether variations in their core transcriptomic signature could be recovered from bulk RNAseq of either total naive or effector Tregs sorted from AD patients, and thus help stratifying patients according to rate of disease progression and/or disease stages. However, no such stratification of patients could be observed when assessing, within total naive or effector Tregs, the 120 top differentially expressed genes from the PD1^+^ naive Tregs core transcriptomic signature (Supplementary Figure 4). Hence, such core signature cannot account by itself for patient stratification, which most likely relies on more complex interplay between different peripheral immune subsets.

### Selected parameters of Tregs immunophenotypes predict the rate of decline in prodromal AD patients

To further assess the pathophysiological relevance of Tregs phenotypes and their intricate interplay in disease course, we evaluated their predictive value for defining the rate of disease progression after two years. We thus aimed to establish logistic regression models to predict the rate of progression outcome, for both the cognitive and functional scale, of either all patients, or only patients at the prodromal or dementia stage.

To first consolidate the statistical relevance of predictors, we implemented univariate logistic regression models according to disease stages and rate of disease progression, with age taken as a covariate. These univariate logistic regression models were established for all the parameters mentioned before, namely the frequencies of Tregs and of Tregs subsets (Supplementary Table 1), the expression level of CD25, and the frequency of CD39^+^ or PD1^+^ cells in each of these Tregs subsets (Supplementary Table 2). The frequency of effector Tregs appeared to negatively correlate with the functional rate of disease progression (Supplementary Table 1). Of note, the frequency of total Tregs also appeared to negatively correlate with the rate of disease progression in AD patients at the dementia stage (Supplementary Table 1). Finally, frequencies of CD39^+^ or PD1^+^ naive Tregs appeared to negatively correlate with the rate of disease progression in patients at the prodromal stage of the disease (Supplementary Table 2). The frequencies of effector and terminal effector Tregs (Supplementary Table 1), the expression of CD25 in any subsets of Tregs, and the expression of CD39 or PD1 in effector and terminal effector Tregs did not appear to correlate with the rate of disease progression, with the exception of CD25 level and the frequency of CD39^+^ cells within terminal effector Tregs, which appeared negatively correlated with the cognitive rate of disease progression, only for patients with dementia (Supplementary Table 2).

We then proceeded by adding previously mentioned predictors, such as the frequencies of different Tregs populations and the frequencies of each of these Tregs subsets expressing CD39 and/or PD1, in multivariate logistic regression models. We further refined the prediction model by successively removing predictors that did not achieve significance in the multivariate logistic regression by a backward elimination process, while aiming to preserve the Akaike information criterion (AIC), an estimator of model prediction error. After this incremental reduction of variables, we finally established a multivariate logistic regression that we called “Model 1”, based on the frequencies of i) effector Tregs, ii) naive Tregs co-expressing CD39 and PD1 (CD39^+^PD1^+^ naive Tregs), and iii) PD1^+^ effector Tregs, with age taken as a covariate for all three variables.

We noticed that the different variables integrated into the model performed differently according to the scale over which the rate of disease progression was evaluated. Namely, the frequencies of CD39^+^PD1^+^ naive Tregs and PD1^+^ effector Tregs were significant in the model when established on all cognitive slow and fast decliner patients, while the frequency of effector Tregs was the only significant variable in the model when established on all functional slow and fast decliner patients (Table 2). Interestingly, the frequency of CD39^+^PD1^+^ naive Tregs correlated negatively, while the frequency of PD1^+^ effector Tregs correlated positively, with the rate of cognitive decline.

**Table 2:** Descriptive analysis of Model 1 variables according to the scale of decline and the disease stage the model is established upon. “Model 1” logistic regression established on the frequencies of effector Tregs, CD39^+^PD1^+^ naive Tregs, and PD1^+^ effector Tregs. This model was iteratively established between i) all patients, ii) MCI-AD patients, or iii) D-AD patients, based either on the rate of cognitive decline or functional scale for disease progression. Slow decliner patients were taken as reference. Age was taken as a covariate for all variables. The first p-value column represents the Wald’s test p-values corrected by the Benjamini & Hochberg procedure. The second p-value column corresponds to the uncorrected Likelihood Ratio test p-values against the (k-1) model.

| Group comparison | Variables (frequency) | Estimates | Standard errors | Z-val. | P-val. | Residual deviances | P-val. |
|---|---|---|---|---|---|---|---|
| coFD versus coSD |  |  |  |  |  |  |  |
|  | effector Tregs | -0,0005 | 0,0004 | -1,54 | 0,123 | 75,1 | **0,011** |
|  | CD39<sup>+</sup> PD1<sup>+</sup> naive Tregs | -0,0090 | 0,0033 | -2,69 | **0,007** | 69,1 | **0,014** |
|  | PD1<sup>+</sup> effector Tregs | 0,0045 | 0,0021 | 2,17 | **0,030** | 63,8 | **0,022** |
| MCI-AD coFD versus MCI-AD coSD |  |  |  |  |  |  |  |
|  | effector Tregs | -0,0004 | 0,0005 | -0,80 | 0,422 | 47,3 | 0,054 |
|  | CD39<sup>+</sup> PD1<sup>+</sup> naive Tregs | -0,0122 | 0,0048 | -2,51 | **0,012** | 40,0 | **0,007** |
|  | PD1<sup>+</sup> effector Tregs | 0,0058 | 0,0030 | 1,94 | 0,053 | 35,4 | **0,032** |
| D-AD coFD versus D-AD coSD |  |  |  |  |  |  |  |
|  | effector Tregs | -0,0008 | 0,0005 | -1,40 | 0,161 | 27,8 | 0,098 |
|  | CD39<sup>+</sup> PD1<sup>+</sup> naive Tregs | -0,0044 | 0,0055 | -0,80 | 0,422 | 27,6 | 0,694 |
|  | PD1<sup>+</sup> effector Tregs | 0,0029 | 0,0030 | 0,98 | 0,326 | 26,6 | 0,310 |
| fnFD versus fnSD |  |  |  |  |  |  |  |
|  | effector Tregs | -0,0011 | 0,0004 | -2,82 | **0,005** | 62,5 | **< 0.001** |
|  | CD39<sup>+</sup> PD1<sup>+</sup> naive Tregs | -0,0044 | 0,0026 | -1,70 | 0,088 | 61,1 | 0,242 |
|  | PD1<sup>+</sup> effector Tregs | 0,0031 | 0,0022 | 1,44 | 0,150 | 58,8 | 0,129 |
| MCI-AD fnFD versus MCI-AD fnSD |  |  |  |  |  |  |  |
|  | effector Tregs | -0,0013 | 0,0006 | -2,12 | **0,034** | 38,8 | **0,002** |
|  | CD39<sup>+</sup> PD1<sup>+</sup> naive Tregs | -0,0088 | 0,0038 | -2,28 | **0,023** | 35,9 | 0,089 |
|  | PD1<sup>+</sup> effector Tregs | 0,0073 | 0,0041 | 1,76 | 0,079 | 30,9 | **0,026** |
| D-AD fnFD versus D-AD fnSD |  |  |  |  |  |  |  |
|  | effector Tregs | -0,0013 | 0,0006 | -2,04 | **0,042** | 23,3 | **0,019** |
|  | CD39<sup>+</sup> PD1<sup>+</sup> naive Tregs | 0,0038 | 0,0071 | 0,54 | 0,591 | 23,1 | 0,634 |
|  | PD1<sup>+</sup> effector Tregs | -0,0010 | 0,0033 | -0,31 | 0,758 | 23,0 | 0,758 |

When established on patients with dementia, the different variables of model 1 were not significant to predict the rate of disease progression, whether based on the cognitive or functional scale, with the exception of effector Tregs frequency when applied to the functional scale of disease progression (Table 2).

We then aimed at validating the strength of our logistic regression models. Due to the limited number of patients in our study, we used a bootstrap approach to evaluate the reliability of our logistic regression models. Such approach allows for the calculation of confidence intervals of the odds-ratios given by a logistic regression. This is implemented by running multiple iterations of logistic regression modelling on random batches of samples from a given population. After enough repetitions, this allows for the evaluation of potential sample-related background and relevance of the modelling strategy established in the study sample. When implemented for the cognitive scale of disease progression, the 95% confidence interval of the odds-ratio of both the frequencies of CD39^+^PD1^+^ naive Tregs and PD1^+^ effector Tregs did not encompass the inflexion point of 1, confirming that even with random subsampling of the study population the same correlation is accurately observed (Figure 4A, Supplementary Table 3). When a similar validation process was applied to Model 1 based on the functional scale of disease progression, only the odds-ratio of effector Tregs frequency was validated by the bootstrap approach (Supplementary Figure 5, Supplementary Table 3).

**Figure 4:**
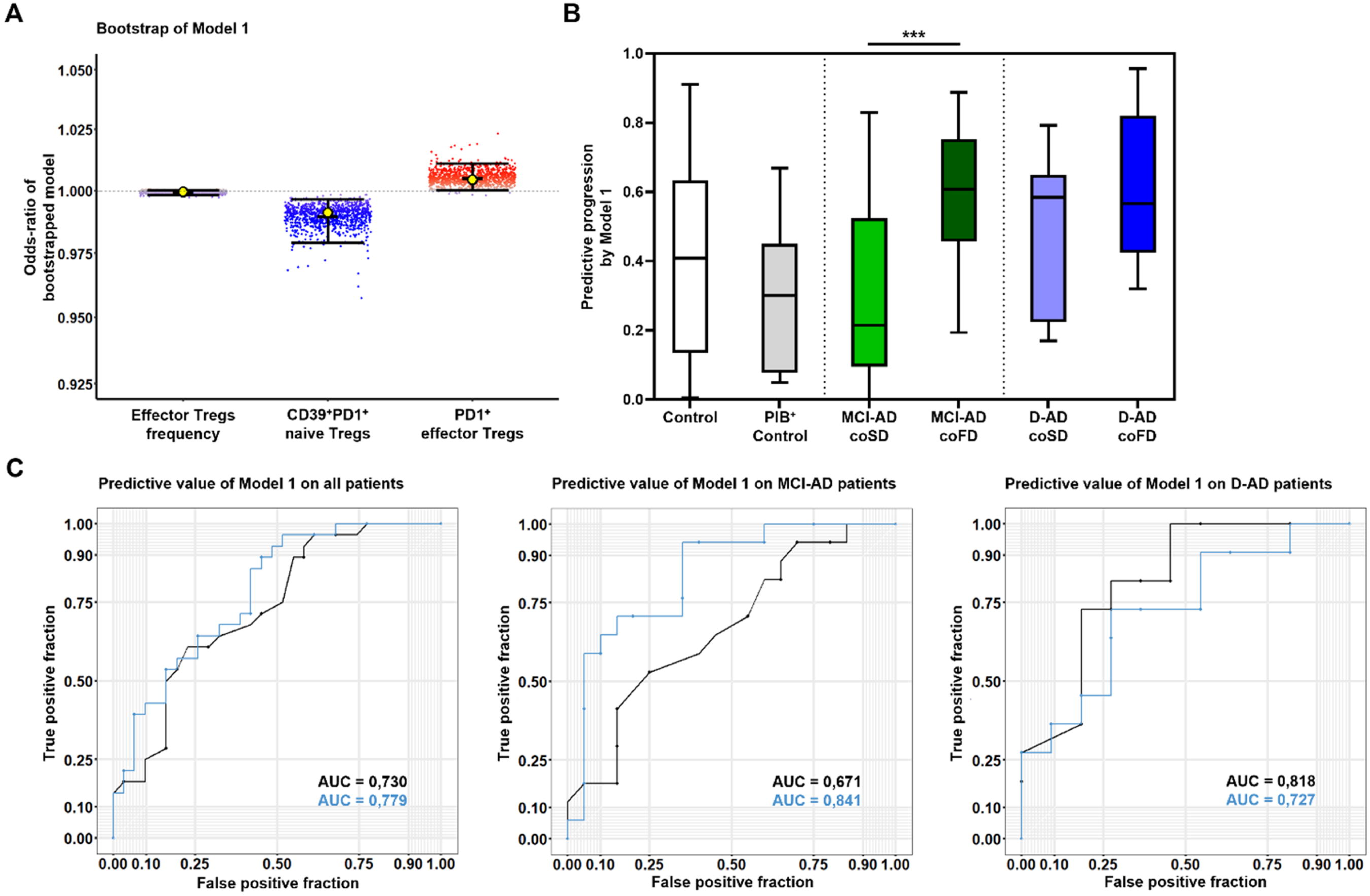
Model 1 appears as a good predictor for the rate of cognitive decline in prodromal AD patients. **A**. Bootstrap approach validation of Model 1 established on cognitive Slow vs cognitive Fast decliner MCI-AD patients, with age taken as a covariate for every variable. Data represented on error bars are 95% confidence interval limits calculated after 1000 iterations of the bootstrap. Plotted in yellow are the odds-ratios of the model on the whole study population. **B.** Boxplot representing the predictive score for cognitive decline established on Model 1 for all subjects included in the study. Data are presented as Mean +/− SEM. Mann-Whitney test. *p < 0.05; **p < 0.01; ***p < 0.001. **C**. ROC Curves for predicting the rate of cognitive decline between slow and fast decliners in all patients included in the study (left panel), MCI-AD patients only (middle panel), or D-AD patients only (right panel). Represented here are the fitness curves obtained with i) Model 1 as described above (blue), or ii) a logistic regression model based solely on the age of patients taken here as a reference (black).

We then assessed the performance of our model over the prediction of the rate of cognitive decline of patients after 2 years. We also performed the same modeling on healthy controls and PiB^+^ controls to investigate whether they would behave similarly. As expected from our previous results, this predictive modeling was significant when applied on patients at the prodromal stage, but did not perform well for patients with dementia (Figure 4B). PiB^+^ controls did not show any difference when compared to the rest of the control group.

To confirm the predictive value of our model, we compared a ROC modeling of Model 1 to a univariate logistic regression based solely on the age of patients, which is considered the most reliable, albeit imperfect, predictor for the rate of cognitive decline in clinical practice, with younger patients tending to progress more rapidly than older ones. As expected, our Model 1 did not perform well in patients with dementia, but did largely increase the AUC for predicting the rate of cognitive decline in patients at the prodromal stage (+ 0.17) (Figure 4C). As results were opposed between patients at the prodromal and dementia stage, no clear performance increase was observed in the general population of patients.

The same tendencies were observed for the predictive value of Model 1 when implemented for the functional scale of disease progression, for which it also allowed a better prediction in the ROC modeling over the model just based on the age, with an increase of 0.15 in the AUC (Supplementary Figure 5B-C).

Overall, Model 1 appears a potent tool to stratify prodromal patients according to their rate of disease progression over two years, whether based on the cognitive or functional scale of decline. Studying the expression of CD39 and PD1 in subsets of Tregs thus appears of predictive value for the risk of fast cognitive decline in the upcoming two years in AD patients at the prodromal stage. More precisely, the combined i) decreased frequency of effector Tregs, ii) decreased frequency of CD39^+^PD1^+^ naive Tregs, and iii) increased frequency of PD1^+^ effector Tregs, was associated with a higher risk of fast cognitive decline in prodromal AD patients (Supplementary Graphical Abstract).

### Adding measure of central neuroinflammation by [^18^F]DPA-714 PET imaging predicts the rate of cognitive decline in all patients

We previously evidenced that modulation of peripheral Tregs impacts both the rate of disease progression and brain neuroinflammatory response in a mouse model of AD-like pathology^20^. As our previous studies showed that different brain neuroinflammation profiles and dynamics were observed in slow vs fast decliner patients, we then aimed to improve the predictivity of our Tregs-based model by further implementing a molecular imaging marker of neuroinflammation^32^. We thus generated a second predictive model, called “Model 2”, by adding into Model 1 the level of [^18^F]DPA-714 binding (global cortical index) measured at the inclusion in the study. Both the age and the TSPO genotype were taken as covariates for this variable, and TSPO low affinity binders were excluded of this analysis.

As observed before, the frequencies of CD39^+^PD1^+^ naive Tregs and PD1^+^ effector Tregs were significant in the model established on all cognitive slow and fast decliner patients, whereas the [^18^F]DPA-714 binding was significant in both mixed and high affinity binders in the model established on all patients, on both the cognitive and functional scales (Table 3). [^18^F]DPA-714 binding correlated negatively with the rate of cognitive decline at similar levels between mixed and high affinity patients. These results confirm the correlation we previously described between high initial [^18^F]DPA-714 binding and favorable clinical outcome in AD^32^.

**Table 3:** Descriptive analysis of Model 2 variables according to the scale of decline and the disease stage the model is established upon. “Model 2” logistic regression established on the frequencies of effector Tregs, CD39^+^PD1^+^ naive Tregs, PD1^+^ effector Tregs, and the DPA score in TSPO mixed or high affinity binders. This model was iteratively established between i) all patients, ii) MCI-AD patients, or iii) D-AD patients, based either on the rate of cognitive decline or functional scale for disease progression. Slow decliner patients were taken as reference. Age was taken as a covariate for all variables and TSPO binding affinity taken as a covariate for DPA. The first p-value column represents the Wald’s test p-values corrected by the Benjamini & Hochberg procedure. The second p-value column corresponds to the uncorrected Likelihood Ratio test p-values against the (k-1) model.

| Group comparison | Variables | Estimates | Standard errors | Z-val. | P-val. | Residual deviances | P-val. |
|---|---|---|---|---|---|---|---|
| coFD versus coSD |  |  |  |  |  |  |  |
|  | effector Tregs frequency | -0,0002 | 0,0005 | -0,42 | 0,677 | 60,1 | **0,006** |
|  | CD39<sup>+</sup> PD1<sup>+</sup> naive Tregs frequency | -0,0097 | 0,0039 | -2,52 | **0,012** | 56,0 | **0,043** |
|  | PD1<sup>+</sup> effector Tregs frequency | 0,0089 | 0,0036 | 2,44 | **0,015** | 49,0 | **0,008** |
|  | [<sup>18</sup>F]DPA-714 (TSPO MAB) | -0,0796 | 0,0308 | -2,59 | **0,010** |  |  |
|  | [<sup>18</sup>F]DPA-714 (TSPO HAB) | -0,0822 | 0,0324 | -2,53 | **0,011** |  |  |
| MCI-AD coFD versus MCI-AD coSD |  |  |  |  |  |  |  |
|  | effector Tregs frequency | -0,0001 | 0,0007 | -0,12 | 0,905 | 40,1 | **0,018** |
|  | CD39<sup>+</sup> PD1<sup>+</sup> naive Tregs frequency | -0,0098 | 0,0048 | -2,05 | **0,041** | 34,3 | **0,016** |
|  | PD1<sup>+</sup> effector Tregs frequency | 0,0061 | 0,0037 | 1,64 | 0,100 | 29,0 | **0,021** |
|  | [<sup>18</sup>F]DPA-714 (TSPO MAB) | -0,0837 | 0,0441 | -1,90 | 0,058 |  |  |
|  | [<sup>18</sup>F]DPA-714 (TSPO HAB) | -0,0809 | 0,0464 | -1,74 | 0,081 |  |  |
| D-AD coFD versus D-AD coSD |  |  |  |  |  |  |  |
|  | effector Tregs frequency | -0,0010 | 0,0013 | -0,77 | 0,443 | 19,4 | 0,114 |
|  | CD39<sup>+</sup> PD1<sup>+</sup> naive Tregs frequency | -0,0159 | 0,0139 | -1,14 | 0,252 | 19,4 | 0,890 |
|  | PD1<sup>+</sup> effector Tregs frequency | 0,0255 | 0,0185 | 1,38 | 0,168 | 16,9 | 0,111 |
|  | [<sup>18</sup>F]DPA-714 (TSPO MAB) | -0,1649 | 0,1235 | -1,34 | 0,182 |  |  |
|  | [<sup>18</sup>F]DPA-714 (TSPO HAB) | -0,1651 | 0,1162 | -1,42 | 0,155 |  |  |
| fnFD versus fnSD |  |  |  |  |  |  |  |
|  | effector Tregs frequency | -0,0004 | 0,0007 | -0,64 | 0,520 | 51,0 | **< 0.001** |
|  | CD39<sup>+</sup> PD1<sup>+</sup> naive Tregs frequency | -0,0055 | 0,0035 | -1,54 | 0,123 | 48,6 | 0,122 |
|  | PD1<sup>+</sup> effector Tregs frequency | 0,0057 | 0,0041 | 1,40 | 0,161 | 46,7 | 0,176 |
|  | [<sup>18</sup>F]DPA-714 (TSPO MAB) | -0,1413 | 0,0481 | -2,94 | **0,003** |  |  |
|  | [<sup>18</sup>F]DPA-714 (TSPO HAB) | -0,1185 | 0,0406 | -2,92 | **0,003** |  |  |
| MCI-AD fnFD versus MCI-AD fnSD |  |  |  |  |  |  |  |
|  | effector Tregs frequency | -0,0028 | 0,0017 | -1,59 | 0,112 | 31,4 | **0,001** |
|  | CD39<sup>+</sup> PD1<sup>+</sup> naive Tregs frequency | -0,0189 | 0,0114 | -1,66 | 0,098 | 27,6 | 0,053 |
|  | PD1<sup>+</sup> effector Tregs frequency | 0,0190 | 0,0127 | 1,50 | 0,134 | 19,8 | **0,005** |
|  | [<sup>18</sup>F]DPA-714 (TSPO MAB) | -0,0908 | 0,0561 | -1,62 | 0,105 |  |  |
|  | [<sup>18</sup>F]DPA-714 (TSPO HAB) | -0,0645 | 0,0463 | -1,39 | 0,164 |  |  |
| D-AD fnFD versus D-AD fnSD |  |  |  |  |  |  |  |
|  | effector Tregs frequency | 0,0102 | 128,7176 | 0,00 | 1,000 | 18,5 | 0,100 |
|  | CD39<sup>+</sup> PD1<sup>+</sup> naive Tregs frequency | 0,0008 | 610,3345 | 0,00 | 1,000 | 18,4 | 0,881 |
|  | PD1<sup>+</sup> effector Tregs frequency | 0,0865 | 311,2883 | 0,00 | 1,000 | 17,8 | 0,435 |
|  | [<sup>18</sup>F]DPA-714 (TSPO MAB) | -2,0934 | 3520,0761 | 0,00 | 1,000 |  |  |
|  | [<sup>18</sup>F]DPA-714 (TSPO HAB) | -1,7654 | 3342,5888 | 0,00 | 1,000 |  |  |

When established for the cognitive scale of disease progression, the 95% confidence interval of the odds-ratio for the frequencies of CD39^+^PD1^+^ naive Tregs and PD1^+^ effector Tregs, and for [^18^F]DPA-714 binding score did not encompass the inflexion point of 1, confirming that even with random subsampling of the population the same correlation is accurately observed (Figure 5A, Supplementary Table 3). When a similar validation process was applied to the Model 2 based on the functional decline scale, only the odds-ratio of the [^18^F]DPA-714 binding was validated by the bootstrap approach (Supplementary Figure 6, Supplementary Table 3).

**Figure 5:**
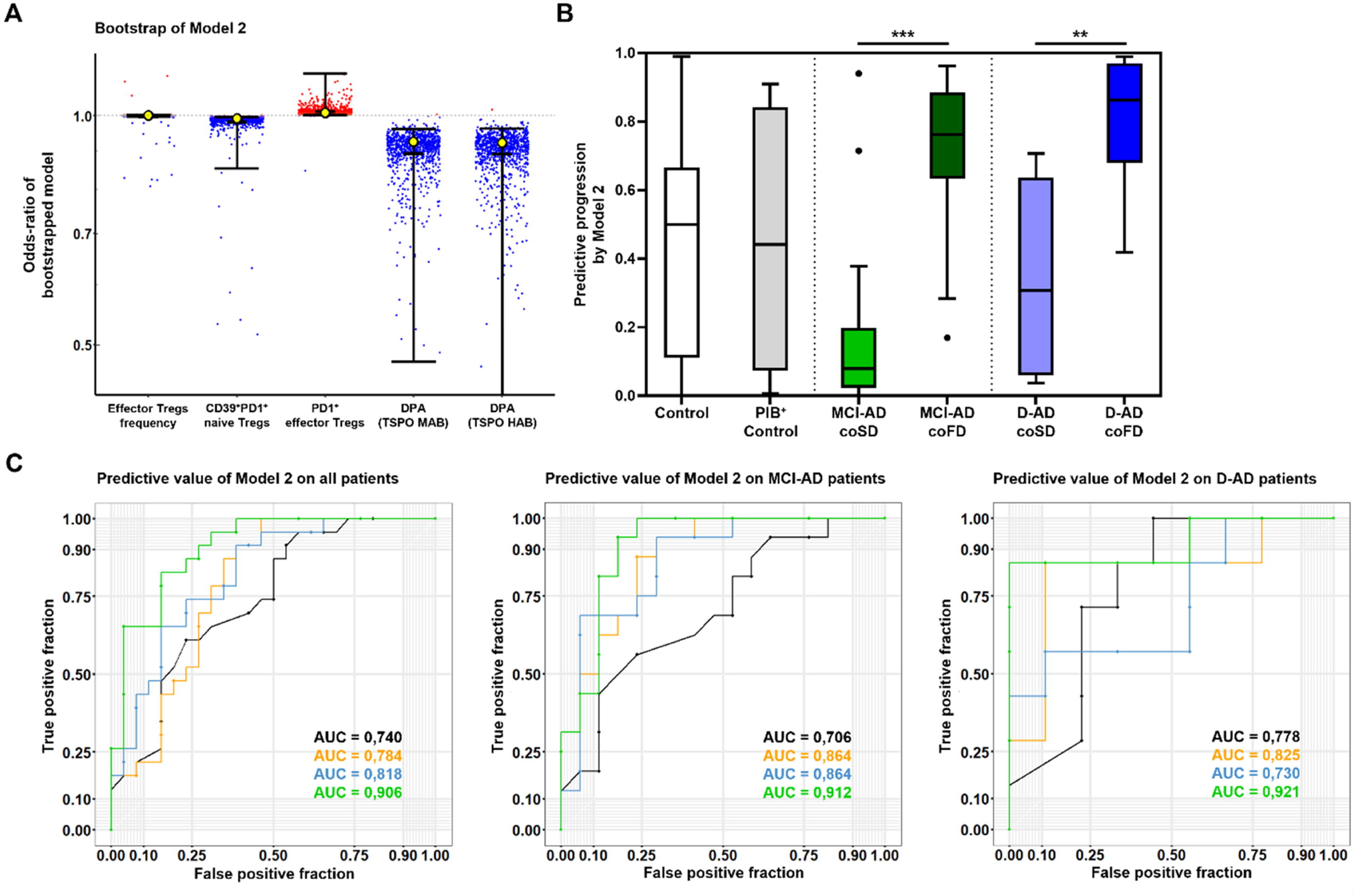
Combining Tregs immunophenotypes and imaging markers of brain neuroinflammation predicts the rate of cognitive decline in all patients. **A.** Bootstrap approach validation of Model 2 established on all cognitive Slow vs cognitive Fast decliner AD patients, with age taken as a covariate for every variable and TSPO binding affinity taken as a covariate for DPA score. Data represented on error bars are 95% confidence interval limits calculated after 1000 iterations of the bootstrap. Plotted in yellow are the odds-ratios of the model on the whole study population. **B.** Boxplot representing the predictive score for cognitive decline established on Model 2 for all subjects included in the study. Data are presented as Mean +/− SEM. Mann-Whitney test. *p < 0.05; **p < 0.01; ***p < 0.001. **C**. ROC Curves for predicting the rate of cognitive decline between slow and fast decliners in all patients included in the study (left panel), MCI-AD patients only (middle panel), or D-AD patients only (right panel). Represented here are the fitness curves obtained with i) Model 2 as described above (green), ii) a logistic regression model based solely on the DPA score of patients taken here as one reference (orange), iii) Model 1 as described previously (blue), or iv) a logistic regression model based solely on the age of patients taken here as another reference (black).

We then investigated whether Model 2 could predict the rate of disease progression at different disease stages. The predictive modeling was significant when applied on patients at both the prodromal and dementia stage, when established either on the cognitive (Figure 5B) or functional (Supplementary Figure 6) scale of decline.

We then evaluated the ROC modeling of Model 2 for predicting cognitive decline compared to i) univariate logistic regression based solely on the age of patients, ii) univariate logistic regression based solely on [^18^F]DPA-714 binding score, and iii) Model 1. Model 2 performed slightly better in prodromal patients than both Model 1 (AUC + 0.05) and the model based only on [^18^F]DPA-714 binding score (AUC + 0.05). Model 2 also performed better in patients at the dementia stage than the model based only on [^18^F]DPA-714 binding score (AUC + 0.10). Interestingly, the performance of Model 2 on all grouped patients was thus much better, with an increased performance compared to either the model based only on [^18^F]DPA-714 binding score (AUC + 0.12) or to Model 1 (AUC + 0.09) (Figure 5C).

Model 2 did not appear to bring any additive value to the predictive model based solely on the [^18^F]DPA-714 binding score when implemented for the functional scale of decline, suggesting that [^18^F]DPA-714 binding by itself is sufficient enough to predict the rate of functional decline (Supplementary Figure 6).

Overall, predictive Model 2 combining both Tregs immunophenotypes and [^18^F]DPA-714 imaging marker of neuroinflammation allows to efficiently stratify AD patients according to their rate of disease progression based on cognitive decline, independently of initial disease stages. Hence, when combined with [^18^F]DPA-714 imaging, the evaluation of PD1 and CD39 expressions in subsets of Tregs appears of improved predictive value for the rate of cognitive decline in the global population of AD patients, independently of disease stage. More precisely, the combined i) decreased frequency of effector Tregs, ii) decreased frequency of CD39^+^PD1^+^ naive Tregs, iii) increased frequency of PD1^+^ effector Tregs, and iv) decreased binding of [^18^F]DPA-714 in both mixed and high affinity binders, was associated with a higher risk of fast cognitive decline.

## Discussion

Our study focused on analyzing frequencies and functional phenotypes of peripheral Tregs in AD for evaluating their clinical relevance and predictive value over the rate of disease progression. We further investigated the benefits of combining the analysis of peripheral Tregs immunophenotypes together with cortical measure of brain neuroinflammation to better stratify slow and fast decliners. To avoid any misinterpretation, all subjects (including AD patients and controls) were included according to strict clinico-biological criteria, after excluding potentially confounding factors or clinical conditions.

We found that altered profiles of naive Tregs were associated with the rate of disease progression, especially frequencies of PD1^+^ and/or CD39^+^ naive Tregs. These functional subsets appear more strongly associated with the rate of cognitive decline than with disease stage. Combining the analysis of peripheral Tregs immunophenotypes and cortical [^18^F]DPA-714 binding further improved the prediction of cognitive decline over 2 years. Our data suggest that functional subsets of peripheral Tregs might contribute to modulate AD progression, and thus be part of a composite score for predicting the rate of cognitive decline.

Expression of PD1 in conventional T cells has been extensively studied in the context of anti-tumoral therapy. Engagement of PD1 on conventional T cells by PD-L1-expressing cells, such as Tregs, can inhibit T cell functionality and proliferation, and even induce apoptosis. The expression of PD1 on Tregs has been far less investigated. PD1 expression on Tregs was linked with better resistance to apoptosis and survival upon low-dose IL-2 treatment^37^. Lack of PD1 expression in Tregs was associated with increased immunosuppressive activity^24,38^, although another study reported similar immunosuppressive activity in PD1^+^ and PD1^−^ Tregs^37^. CD39 is an ectoenzyme responsible for degradation of extracellular ATP into adenosine. Expression of CD39 in Tregs is commonly associated with strong immunosuppressive activity. A previous report did not identify any variation in CD39 expression on Tregs between healthy controls and AD patients^27^. However, another study described lower PD-L1 and PD-L2 expression on CD8^+^ and CD4^+^ T cells in AD patients, suggesting a potentially altered response to PD1 signaling in the pathology^39^. Here, we evidenced a decreased frequency of double-positive CD39^+^PD1^+^ naive Tregs, and increased frequency of PD1^+^ effector Tregs in AD patients with fast cognitive decline. Functionality of Tregs subsets appears associated mostly with the rate of cognitive decline rather than disease stage. Effector Tregs are activated, highly immunosuppressive cells that differentiate from naive Tregs and are characterized by their lack of CD45RA expression. Different patterns of response towards *in vitro* proliferative stimuli were also reported in effector Tregs compared to their naive counterparts^36^. Induction of PD1 expression on Tregs after low-dose IL-2 immunomodulatory treatment was significantly different between activated and naive cells, suggesting that PD1 expression on Tregs can differ depending on their activation status^37^. Similarly, the functional outcome on Tregs of PD1 expression and/or engagement may also vary according to their activation status. Several reports described reduced frequencies of peripheral Tregs in AD patients, observed more prominently in naive Tregs^27,28^. These results suggest differential variations of Tregs functionality according to their activation status in AD.

Our transcriptomic studies on sorted Tregs subsets suggest increased mitochondrial activity in both naive and effector PD1-expressing Tregs. Of note, Tregs mitochondrial activity was reported to be intricately associated with their immunosuppressive function. Increased oxidative phosphorylation in Tregs was linked to enhanced suppressive functions^40^. Conversely, impaired mitochondrial activity can contribute to abnormal differentiation and altered immunosuppressive function of Tregs^41^. Our transcriptomic data on PD1^+^ Tregs subsets corroborate recent studies evidencing that mitochondrial signaling contributes to orchestrate Tregs metabolic and functional fitness, being instrumental to preserve optimal immunosuppressive functions. Hence, Tregs PD1 expression was directly correlated with their mitochondrial activity and metabolic profile^42^. Increased mitochondrial activity in PD1^+^ Tregs might thus associate with enhanced immunosuppressive functions. Of note, increased levels of mitochondrial oxidative phosphorylation in Tregs appear associated with reduced likelihood of frailty in older individuals^43^. Tregs immunosuppressive functions were also reported to be associated with their expression of CD73 and PD1^30^. Here, we identified correlations between frequencies of PD1^+^ and/or CD39^+^ subsets of Tregs and rate of AD progression. Further deciphering the precise functionality of these Tregs subsets remains needed to better understand their role in AD pathophysiology and rate of disease progression. Expression of PD1 in Tregs was recently linked with their capacity to suppress induction of adaptive immune responses^44^. This suggests that lower frequencies of PD1^+^ Tregs subsets in fast decliner patients could be linked with increased adaptive immune activation against auto-immune targets such as Aβ peptide and/or pathological Tau species. Hence, the role of PD1 in AD progression appears complex. Although interventions aimed at blocking the PD1 pathway were proposed as a potential therapeutic approach in AD for boosting conventional T cell responses and recruitment of immunomodulatory monocyte-derived macrophages^45,46^, data remain debated and to be further confirmed^47,48^. Better understanding the role of PD1 in Tregs immunobiology is definitely required to further define whether and how it could be efficiently targeted for therapeutic purposes in AD.

Most studies analyzing Tregs functionality in AD were focused on whole Tregs. However, previous reports highlighted differences in Tregs responses according to their activation status. Naive Tregs appear more proliferative *in vitro* and more resistant to apoptosis than effector Tregs^36^. PD1 expression in Tregs upon IL-2 stimulation also seems to vary according to their activation status. Effector Tregs display an increased frequency of PD1^+^ cells after IL-2 stimulation, whereas PD1 expression seems unaffected in naive Tregs^37^. Here, we identified variations in the expression of both PD1 and CD39, mainly in naive Tregs, between slow and fast decliner AD patients. Moreover, different subsets of PD1^+^ Tregs differentially associated with the rate of disease progression, suggesting that evaluating PD1 expression in the general population of Tregs would have no predictive value in AD. While the different roles of these Tregs subsets remain to be further studied, analyzing the fine functional heterogeneity of Tregs subpopulations by combining both activation-status and functional markers appears crucial.

Our previous studies identified different dynamic profiles of neuroinflammation in the brain of AD patients according to the rate of cognitive decline. PET imaging analysis using [^18^F]DPA-714, a TSPO marker considered as a measure of brain neuroinflammation, revealed a correlation between the longitudinal variation of neuroinflammation and the rate of cognitive decline over two years^32^. Rate of disease progression could thus vary according to neuroinflammatory profiles, depending on patients rather than disease stages. We previously evidenced a beneficial impact of Tregs in APPPS1 mice, where Tregs protective effects were associated with a modulation of both the microglial response and phenotype of reactive astrocytes associated with Aβ deposits^20,49^. Here, we identify different functional profiles of naive Tregs according to PD1 and CD39 expression, which appear associated with the rate of cognitive decline. Hence, variations in the homeostasis and/or functionality of peripheral Tregs subsets could modulate the dynamics of neuroinflammatory profiles in the brain of AD patients, as reported in murine models of AD-like pathology.

Interestingly, using multivariate logistic regression analyses, we established predictive Model 1, which defined the rate of cognitive decline over 2 years better than a model solely based on age, in prodromal AD patients. Of note, combining the analysis of both peripheral Tregs immunophenotypes and measure of brain neuroinflammation by [^18^F]DPA-714 PET imaging led to even stronger predictive potential in Model 2, independently of disease stage. Such a composite model could be of key added value for better stratifying AD patients included in immunotherapeutic clinical trials^50^, as different immune profiles and rates of disease progression may likely impact treatment efficacy and rate of response. Of note, peripheral Tregs immunophenotyping *per se* could constitute a valuable non-invasive approach for patients at the prodromal stage of AD, including when PET imaging could not be performed.

The main limitation of our study relates to the relatively small number of subjects per group, especially for the slow and fast decliner AD patients with dementia, leading to a certain caution in results. To counterbalance this limitation, we used very strict inclusion and exclusion criteria to avoid potential medical interference. Our results obtained from an exploratory cohort remain to be confirmed in an independent validation cohort.

Overall, we evidenced that decreased frequency of PD1^+^ and/or CD39^+^ naive Tregs is associated with faster cognitive decline in prodromal AD patients. We did not identify any robust direct correlation between Tregs functional profiles and the rate of cognitive decline in patients with AD at dementia stage, suggesting that the phenotypes and/or role of Tregs subsets may vary with disease progression. Tregs may thus be potent modulators of AD progression mostly at early disease stages. Our data support that fine immunophenotypes of Tregs functional subsets, particularly the frequency of PD1^+^ and/or CD39^+^ naive and effector Tregs, may constitute potential predictive peripheral immune biomarkers of clinical interest for refining patient stratification according to the rate of cognitive decline. Further exploration of precise alterations in the homeostasis and functionality of Tregs subsets along disease progression will allow to better understand their role in AD pathophysiology, and open new immunotherapeutic avenues, especially for patients with fast disease progression.

## Acknowledgements

The authors would like to thank chemical/radiopharmaceutical and nursing staff of Service Hospitalier Frederic Joliot for the synthesis of [^11^C]PiB and [^18^F]DPA-714 and patient management, the team of CENIR (Centre de Neuroimagerie de Recherche) in Salpêtrière Hospital for patient management during the MRI acquisition, as well as the study participants. The authors gratefully acknowledge the CEA/I2BM/Neurospin-Paris Descartes University collaboration. The authors also thank Yannick Marie and the staff of the iGenSeq core facility at ICM (Paris, France) for their help with transcriptomics, and Catherine Blanc and Bénédicte Hoareau-Coudert of the CyPS-Pitié-Salpêtrière Platform (Sorbonne University, Paris, France) for their assistance in FACSorting of Tregs subpopulations. The graphical abstract was created with BioRender.com.

## Conflict of interest statement

GD, MS and GSP are listed as co-inventors on a patent application related to this work. GD received *honorarium* as consulting fees from Coya Therapeutics, and lecturer fees from EISAI. MS received *honorarium* as lecturer fees from EISAI and Eli Lilly, and additional meeting participation fees from Eli Lilly. MCP received *honorarium* as a member of operational committee from Fondation Alzheimer. Other authors have no competing interests to declare.

## Funding statement

This work was supported by grants from the French Health Ministry (PHRC) under reference PHRC-0054-N 2010, Institut Roche, Fondation Alzheimer under reference AAP-2019, INSERM and Sorbonne Université.

## Consent statement

Written informed consent was obtained from all subjects prior to participating, according to the Declaration of Helsinki, and has been approved by the French Ethics Committee (CPP Ile-de-France VI).

## Data availability

The datasets and/or related analyses and code used in the current study are available from the corresponding author upon reasonable request.

## Abbreviations

AD: Alzheimer’s disease
AUC: area under curve
CDR: clinical dementia rating
co-: cognitive
D-AD: AD at dementia stage
FD: fast decliner
fn-: functional
MCI: mild cognitive impairments
MMSE: mini-mental state examination
PET: positive amyloid positron emission tomography
SD: slow decliner
Tregs: regulatory T cells
TSPO: translocator protein

## Notes

### Clinical Trial

NCT01775696

### Author Declarations

A French Ethics Committee (CPP Ile-de-France VI) gave ethical approval for this work.

