## Supplementary figures and images for "Functional subsets of regulatory T cells predict the rate of cognitive decline in Alzheimer’s disease"

### Supplementary Figure 1

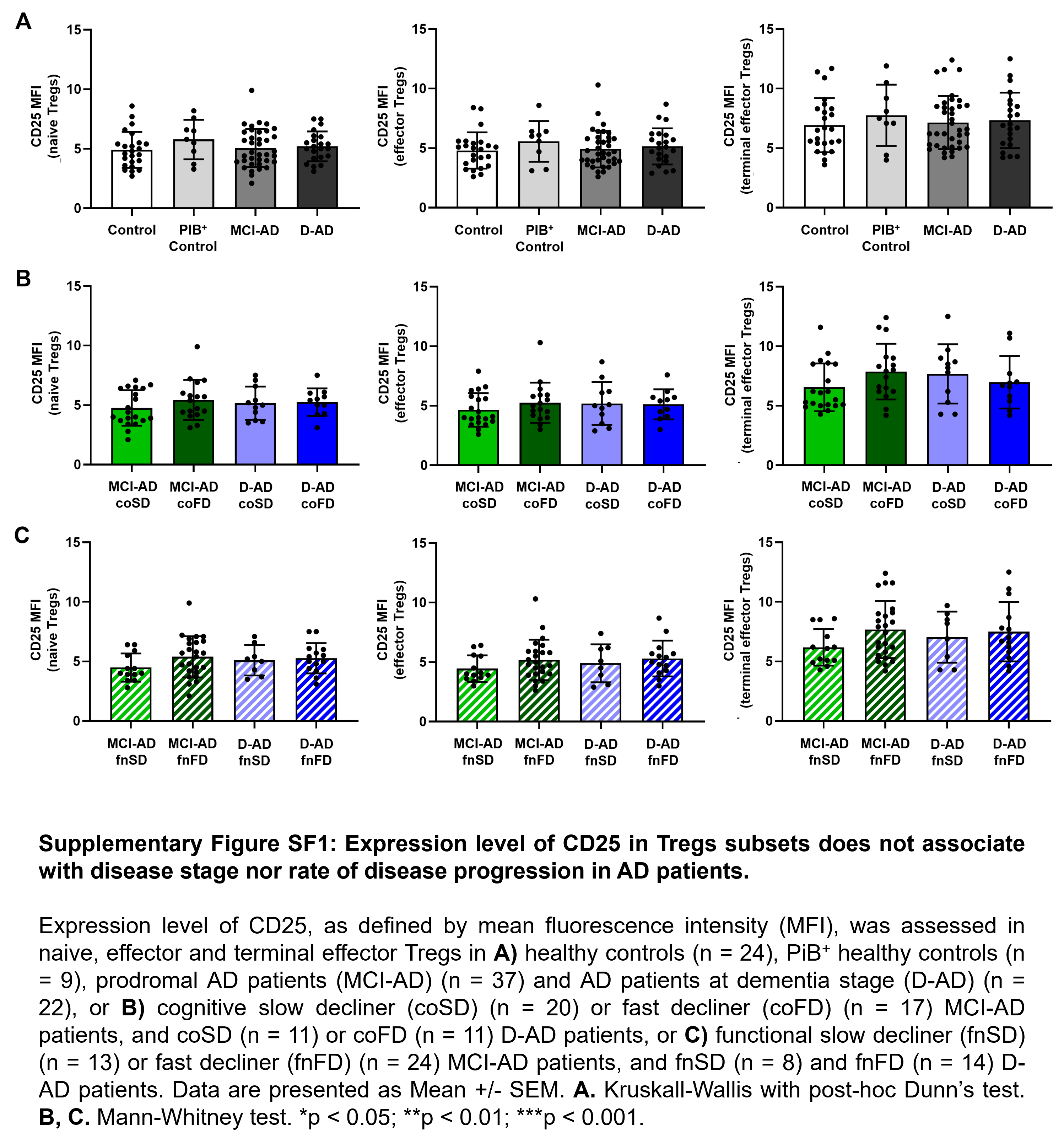

### Supplementary Figure 2

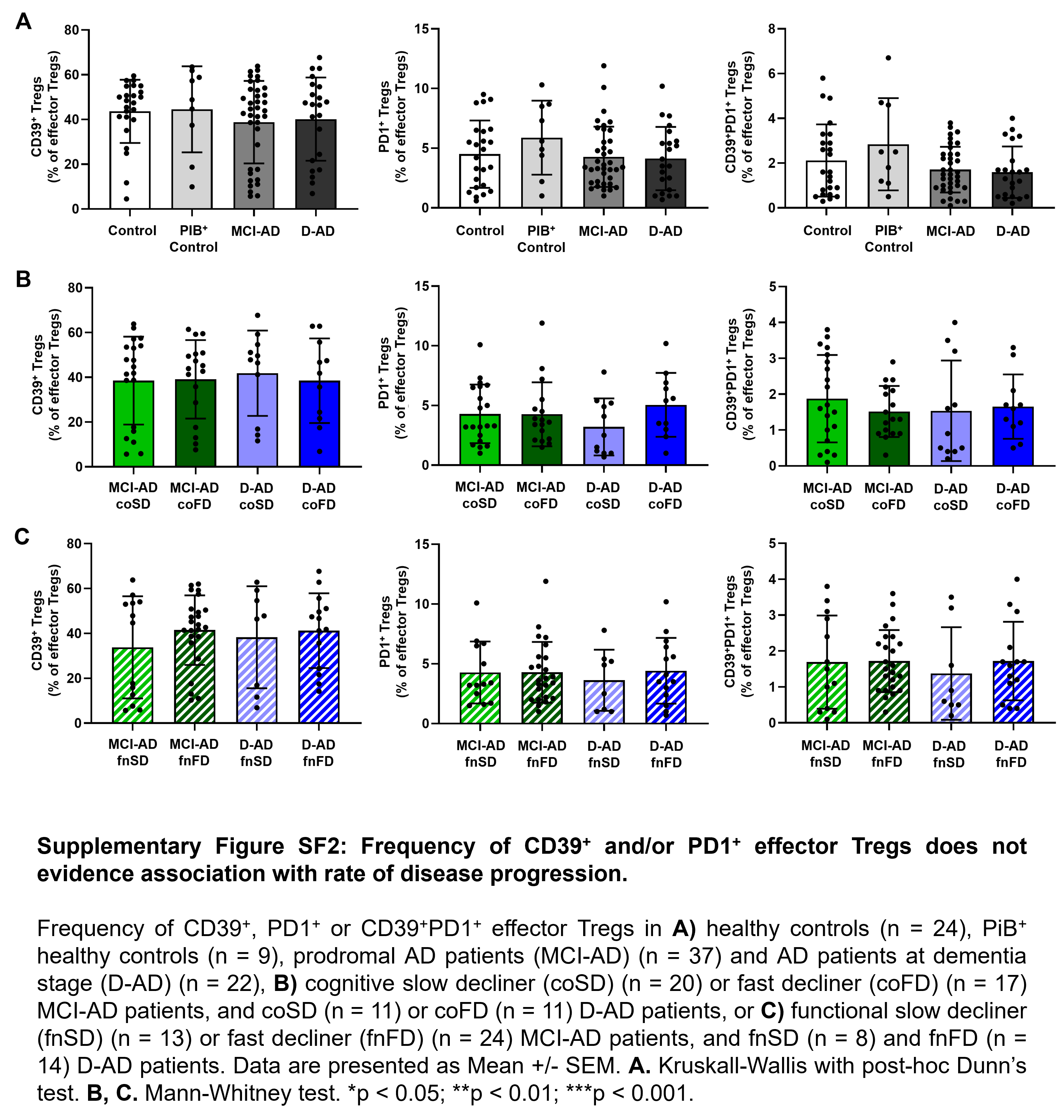

### Supplementary Figure 3

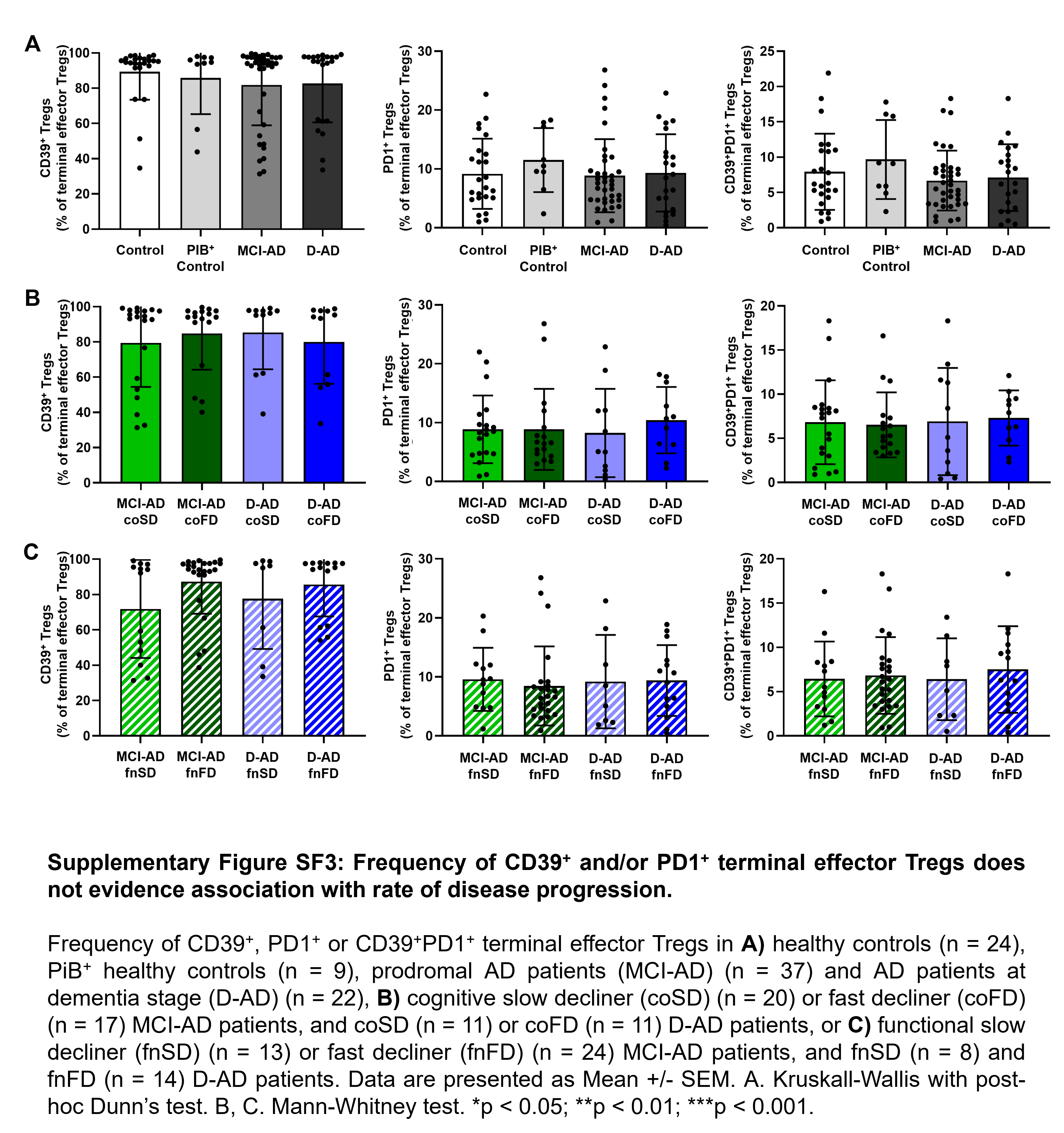

### Supplementary Figure 4

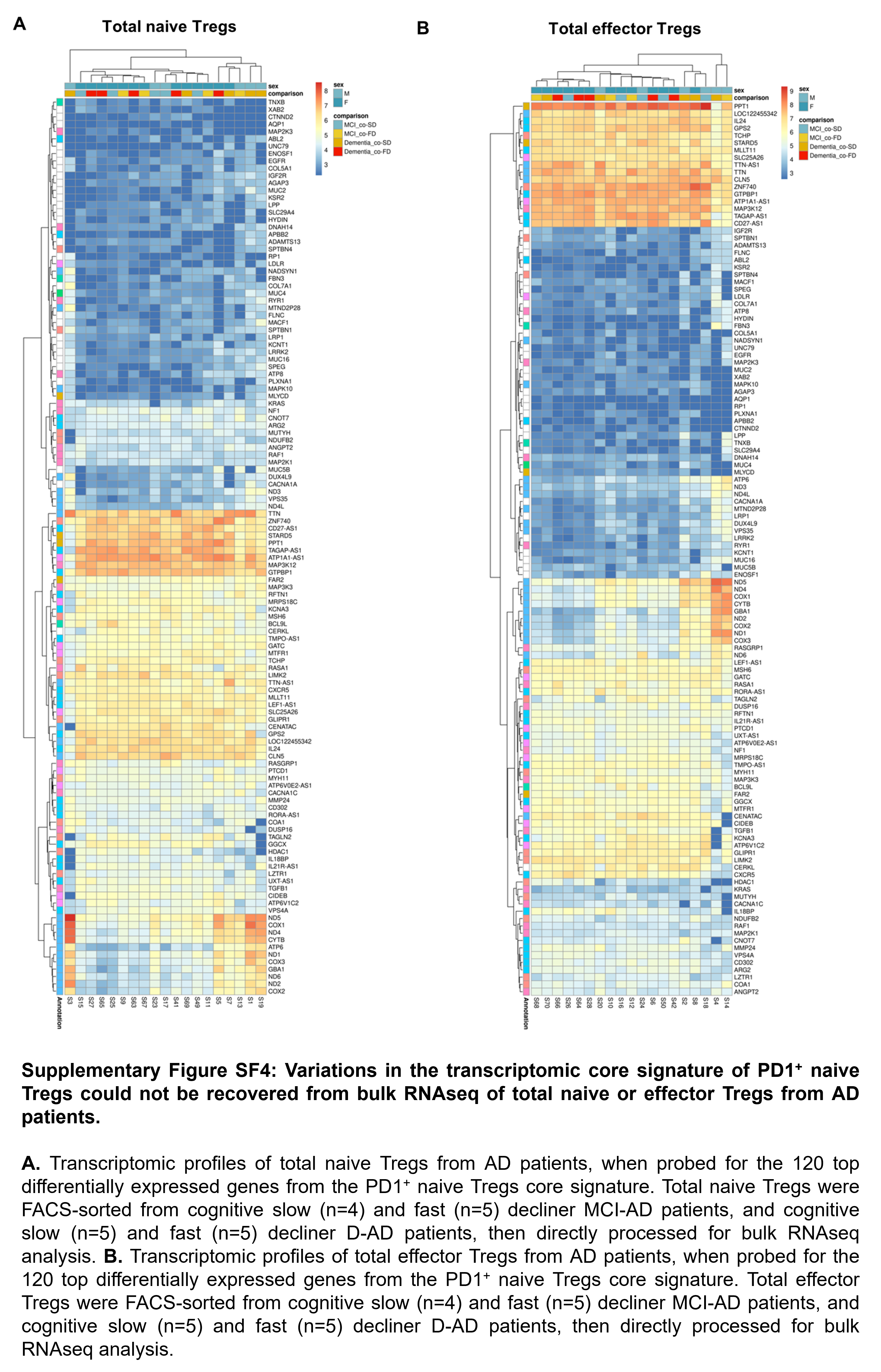

### Supplementary Figure 5

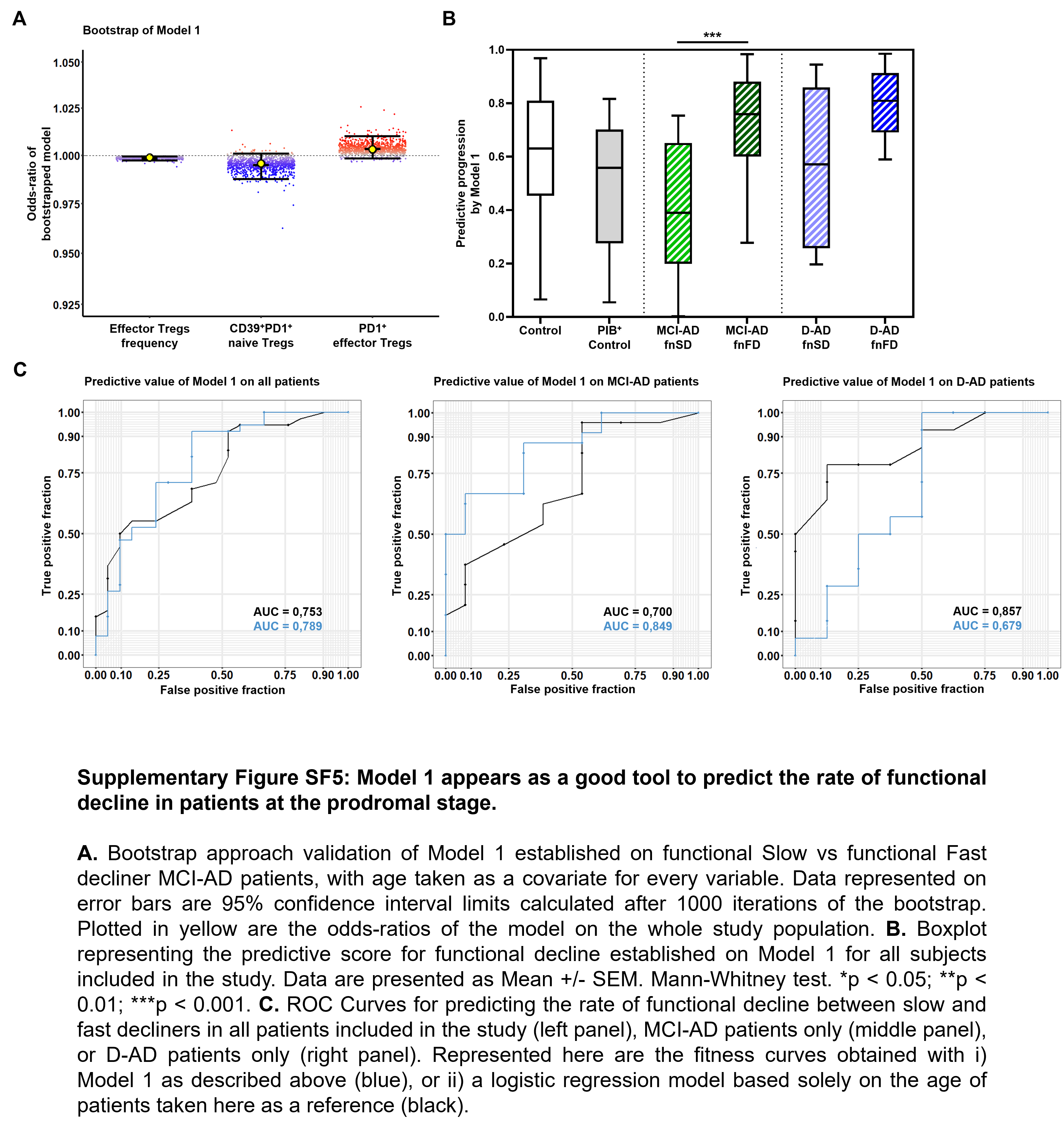

### Supplementary Figure 6

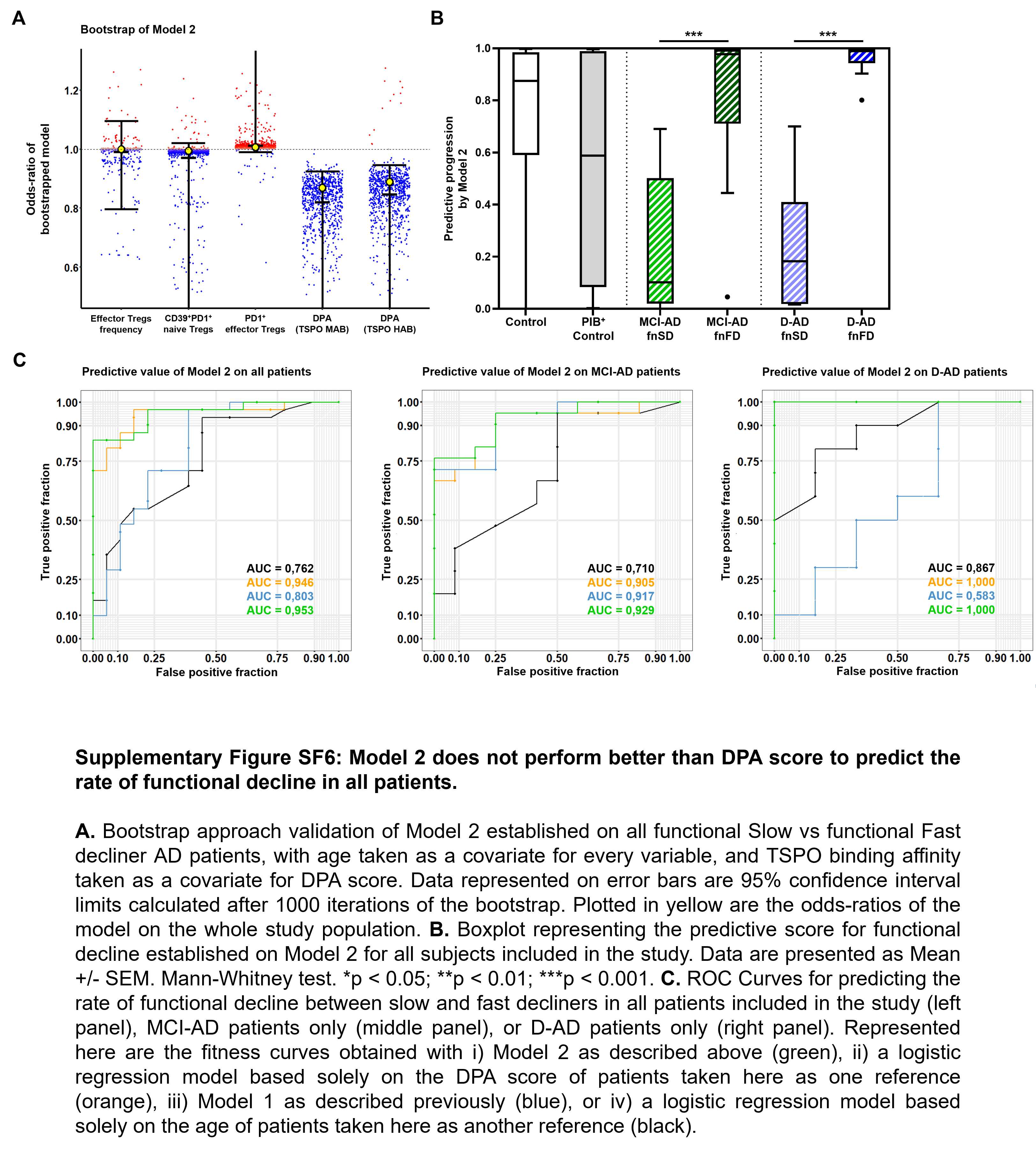
