## Supplementary Table 1 for "Functional subsets of regulatory T cells predict the rate of cognitive decline in Alzheimer’s disease"

| Group comparison | Variables (frequency) | Estimates | Standard errors | Z-val. | P-val. | Residual deviances | P-val. |
| --- | --- | --- | --- | --- | --- | --- | --- |
| MCI-AD versus Control |  |  |  |  |  |  |  |
|  | Tregs | -0,0039 | 0,0018 | -2,14 | **0,033** | 91,8 | **0,025** |
| coFD versus coSD |  |  |  |  |  |  |  |
|  | effector Tregs | -0,0007 | 0,0003 | -2,35 | **0,019** | 75,1 | **0,011** |
| MCI-AD coFD versus MCI-AD coSD |  |  |  |  |  |  |  |
|  | effector Tregs | -0,0007 | 0,0004 | -1,78 | 0,075 | 47,3 | 0,054 |
| MCI-AD fnFD versus MCI-AD fnSD |  |  |  |  |  |  |  |
|  | effector Tregs | -0,0012 | 0,0005 | -2,53 | **0,011** | 38,8 | **0,002** |
| D-AD coFD versus D-AD coSD |  |  |  |  |  |  |  |
|  | Tregs | -0,0129 | 0,0065 | -1,99 | **0,046** | 22,3 | **0,004** |
| D-AD fnFD versus D-AD fnSD |  |  |  |  |  |  |  |
|  | Tregs | -0,0086 | 0,0049 | -1,73 | 0,083 | 23,2 | **0,017** |
|  | effector Tregs | -0,0012 | 0,0006 | -1,99 | **0,046** | 23,3 | **0,019** |

**Supplementary Table ST1: Frequency of effector Tregs inversely correlates slightly with the rate of disease progression.**

Overview of statistically relevant variables when implemented in univariate logistic regressions to discriminate between groups of patients. Variables analyzed were the frequency of i) total Tregs, ii) naive Tregs, iii) effector Tregs, and iv) terminal effector Tregs. Age was taken as a covariate for all variables. These models were first iteratively established between i) PiB^+^ healthy controls, ii) MCI-AD patients, iii) D-AD patients with PiB^-^ healthy controls taken as reference. These models were then iteratively established between iv) all patients, v) MCI-AD patients, or vi) D-AD patients, based either on the rate of cognitive decline or functional scale for disease progression. Slow decliner patients were taken as reference. First p-value column represents the Wald’s test results corrected by the Benjamini & Hochberg procedure. The second p-value column corresponds to the uncorrected Likelihood Ratio test p-values against the (k-1) model. Here are displayed the representative features of the univariate logistic regressions for which the Wald’s test yielded a p-value below 0.1.
