## Supplementary Table 2 for "Functional subsets of regulatory T cells predict the rate of cognitive decline in Alzheimer’s disease"

| Group comparison | Variables | Estimates | Standard errors | Z-val. | P-val. | Residual deviances | P-val. |
| --- | --- | --- | --- | --- | --- | --- | --- |
| D-AD versus Control |  |  |  |  |  |  |  |
|  | CD39^+^ naive Tregs frequency | -0,0007 | 0,0004 | -1,92 | 0,055 | 69,4 | **0,031** |
|  | PD1^+^ naive Tregs frequency | -0,0016 | 0,0009 | -1,78 | 0,076 | 70,6 | 0,062 |
| coFD versus coSD |  |  |  |  |  |  |  |
|  | CD39^+^ naive Tregs frequency | -0,0012 | 0,0004 | -2,80 | **0,005** | 69,4 | **< 0.001** |
| MCI-AD coFD versus MCI-AD coSD |  |  |  |  |  |  |  |
|  | CD39^+^ naive Tregs frequency | -0,0013 | 0,0006 | -2,32 | **0,020** | 41,6 | **0,002** |
|  | PD1^+^ naive Tregs frequency | -0,0022 | 0,0012 | -1,90 | 0,057 | 45,6 | **0,020** |
| MCI-AD fnFD versus MCI-AD fnSD |  |  |  |  |  |  |  |
|  | CD39^+^ naive Tregs frequency | -0,0009 | 0,0004 | -2,28 | **0,022** | 40,9 | **0,008** |
|  | PD1^+^ naive Tregs frequency | -0,0016 | 0,0009 | -1,84 | 0,066 | 44,0 | **0,045** |
| D-AD coFD versus D-AD coSD |  |  |  |  |  |  |  |
|  | CD25 level in terminal effector Tregs | -0,0057 | 0,0034 | -1,68 | 0,094 | 26,7 | 0,052 |
|  | CD39^+^ terminal effector Tregs frequency | -0,0005 | 0,0003 | -1,77 | 0,076 | 26,6 | **0,049** |

**Supplementary Table ST2: Functional profiles of Tregs are affected in fast decliner patients with AD.**

Overview of statistically relevant variables when implemented in univariate logistic regressions to discriminate between groups of patients. Variables analyzed were i) the level of CD25 expression, ii) the frequency of CD39^+^ Tregs subsets, and iii) the frequency of PD1^+^ Tregs subsets. These three variables were analyzed sequentially in naive Tregs, effector Tregs and terminal effector Tregs. Age was taken as a covariate for all variables. These models were first iteratively established between i) PiB^+^ healthy controls, ii) MCI-AD patients, iii) D-AD patients with PiB^-^ healthy controls taken as reference. These models were then iteratively established between iv) all patients, v) MCI-AD patients, or vi) D-AD patients, based either on the rate of cognitive decline or functional scale for disease progression. Slow decliner patients were taken as reference. First p-value column represents the Wald’s test results corrected by the Benjamini & Hochberg procedure. The second p-value column corresponds to the uncorrected Likelihood Ratio test p-values against the (k-1) model. Here are displayed the representative features of the univariate logistic regressions for which the Wald’s test yielded a p-value below 0.1.
