## Supplementary Table 3 for "Functional subsets of regulatory T cells predict the rate of cognitive decline in Alzheimer’s disease"

| Bootstrap Statistics | Variables | Original estimates | Bias | Standard errors | Original odds-ratio | 95% Confidence intervals | |
| --- | --- | --- | --- | --- | --- | --- | --- |
|  |  |  |  |  |  | Min | Max |
| Model 1 _ coFD vs coSD |  |  |  |  |  |  |  |
|  | effector Tregs frequency | -0,0005 | -0,0001 | 0,0004 | 0,9995 | 0,9983 | 1,0001 |
|  | CD39^+^ PD1^+^ naive Tregs frequency | -0,0090 | -0,0014 | 0,0044 | **0,9911** | **0,9793** | **0,9965** |
|  | PD1^+^ effector Tregs frequency | 0,0045 | 0,0006 | 0,0029 | **1,0045** | **1,0002** | **1,0110** |
| Model 1 _ fnFD vs fnSD |  |  |  |  |  |  |  |
|  | effector Tregs frequency | -0,0011 | -0,0002 | 0,0005 | 0,9989 | **0,9975** | **0,9995** |
|  | CD39^+^ PD1^+^ naive Tregs frequency | -0,0044 | -0,0005 | 0,0036 | 0,9956 | 0,9878 | 1,0009 |
|  | PD1^+^ effector Tregs frequency | 0,0031 | 0,0005 | 0,0030 | 1,0031 | 0,9984 | 1,0102 |
| Model 2 _ coFD vs coSD |  |  |  |  |  |  |  |
|  | effector Tregs frequency | -0,0002 | -0,0010 | 0,0183 | 0,9998 | 0,9968 | 1,0012 |
|  | CD39^+^ PD1^+^ naive Tregs frequency | -0,0097 | -0,0690 | 0,6974 | **0,9904** | **0,8525** | **0,9965** |
|  | PD1^+^ effector Tregs frequency | 0,0089 | 0,0958 | 0,9970 | **1,0089** | **1,0020** | **1,1363** |
|  | [^18^F]DPA-714 (TSPO MAB) | -0,0796 | -0,8538 | 9,9872 | **0,9235** | **0,4754** | **0,9608** |
|  | [^18^F]DPA-714 (TSPO HAB) | -0,0822 | -0,9620 | 12,0149 | **0,9211** | **0,4424** | **0,9623** |
| Model 2 _ fnFD vs fnSD |  |  |  |  |  |  |  |
|  | effector Tregs frequency | -0,0004 | -1,315E+09 | 6,338E+10 | 0,9996 | 0,7971 | 1,0961 |
|  | CD39^+^ PD1^+^ naive Tregs frequency | -0,0055 | -4,033E+10 | 4,032E+11 | 0,9946 | 0,0658 | 1,0211 |
|  | PD1^+^ effector Tregs frequency | 0,0057 | 2,587E+10 | 2,635E+11 | 1,0058 | 0,9903 | 12,5839 |
|  | [^18^F]DPA-714 (TSPO MAB) | -0,1413 | -1,215E+12 | 1,136E+13 | **0,8682** | **< 0.0001** | **0,9243** |
|  | [^18^F]DPA-714 (TSPO HAB) | -0,1185 | -1,079E+12 | 1,012E+13 | **0,8883** | **< 0.0001** | **0,9464** |

**Supplementary Table ST3:** **Bootstrap descriptive analysis of Models 1 and 2 variables, established between all patients according to the rate of cognitive or functional decline.**

Bootstrap descriptive variables of i) “Model 1” logistic regression established on the frequencies of effector Tregs, CD39^+^PD1^+^ naive Tregs, PD1^+^ effector Tregs, and ii) “Model 2” established on the frequencies of effector Tregs, CD39^+^PD1^+^ naive Tregs, PD1^+^ effector Tregs and the DPA score in TSPO mixed or high affinity binders. These models were established between all patients, based either on the cognitive or functional decline scale for rate of disease progression. Slow decliner patients were taken as reference. Age was taken as a covariate for all variables and TSPO binding affinity taken as a covariate for DPA.
